# Multi-Ancestry Drug-Target Mendelian Randomisation and 83-Subpopulation GenomeIndia Translational Audit of Incretin, Hepatic, and Inflammatory Therapeutic Targets

**DOI:** 10.64898/2026.12.18.26370935

**Authors:** Soumyajit Mondal, Atanu Kumar Dutta

## Abstract

**Background:** Drug-target Mendelian randomisation (MR) accelerates therapeutic validation for cardiometabolic, hepatic, and inflammatory targets, but European-centric genetic instruments may not transfer equitably across India’s 83 endogamous subpopulations.

**Methods:** We performed multi-ancestry cis-MR (±200 kb) and multi-signal colocalisation (coloc.abf and coloc.susie) across eight therapeutic targets (*GLP1R*, *GIPR*, *SLC5A2*, *PNPLA3*, *HSD17B13*, *IL6R*, *TYK2* proxied by WBC count, and *JAK2*), applied an analytical erythrocytic HbA_1c_ sensitivity screen, triangulated hepatic and renal endpoints across external GWAS, and conducted a calibrated 83-subpopulation GenomeIndia transferability and allele-number-weighted Wahlund audit (*B* = 2,000 parametric bootstrap; *N* = 9,768).

**Results:** *PNPLA3*-proxied ALT lowering protected against FinnGen R13 MASLD, biopsy-proven MASLD (OR 0.0018, *P* = 2.60 × 10^−49^), cirrhosis (OR 0.015, *P* = 2.29 × 10^−88^), and MRI-PDFF liver fat (*β* = −1.99), with strong coloc.susie support (PP_H4_ = 0.95–1.00). *HSD17B13* protected against biopsy-proven MASLD (OR 0.072, *P* = 0.023) and cirrhosis (OR 0.073, *P* = 4.75 × 10^−6^), whereas no clear MRI-PDFF association was detected (*β* = −0.133, 95% CI −0.486 to +0.219, *P* = 0.458). Colocalisation varied by method: *GIPR*–T2D (0.981) and *IL6R*–RA (0.994) showed strong coloc.susie support, *IL6R*–CAD showed distinct signals (PP_H3_ = 0.964), and *GLP1R*–T2D was discordant (coloc.abf 0.982 vs. coloc.susie 0.197, PP_H3_ = 0.765). Excluding erythrocytic rs8050500 strengthened *SLC5A2*–CKD association within CKDGen (OR 0.288, *P* = 3.85 × 10^−4^; leave-one-out OR 0.260–0.314), whereas FinnGen R13 CKD was directionally consistent but inconclusive (OR 0.682, *P* = 0.415). Matched AN-weighted bootstrapping confirmed subpopulation enrichment for callable *GIPR* (2/8 pLoFs, 84.00×, *P* < 0.0005) and *TMPRSS6* (2/6, 125.69×, *P* = 0.0060), whereas *HFE* (*P* = 0.065) and *IL6R* (*P* = 0.095) were inconclusive.

**Conclusions:** Multi-signal colocalisation, erythrocytic instrument screening, and calibrated 83-subpopulation audits refine drug-target prioritisation for India while delineating locus-specific model uncertainty and recall-by-genotype candidates.

## 1. Introduction

South Asians develop type 2 diabetes (T2D), coronary artery disease (CAD), and metabolic dysfunction-associated steatotic liver disease (MASLD) at younger ages and lower body mass indices than Europeans, yet genetic target validation remains anchored in European cohorts [1–3]. Drug-target *cis*-Mendelian randomisation (*cis*-MR) uses variants within a drug-encoding locus to predict on-target efficacy and mechanism-based safety prior to phase III trials [4, 5], but extending *cis*-MR to India requires addressing three translational gaps.

First, instrumenting incretin receptor agonists and SGLT2 inhibitors (*GLP1R*, *GIPR*, *SLC5A2*) via glycated haemoglobin (HbA_1c_) is vulnerable to non-glycaemic erythrocytic confounding—a critical concern in India where iron-deficiency anaemia, thalassaemia traits, and *G6PD* deficiency are widespread [6–8], even as GLP-1/GIP agonists and SGLT2 inhibitors expand across cardiometabolic care [9–11]. Second, emerging hepatic MASLD targets (*PNPLA3* [12], *HSD17B13* [13]) require cross-ancestry evaluation of extra-hepatic cardiovascular and renal trade-offs [2]. Third, pan-ancestry summaries conceal extreme endogamy across India’s ethnolinguistic groups, underestimating recessive knockout homozygosity and localized pharmacogenomic risk alleles such as *TYK2* p.Pro1104Ala (rs34536443), which confers mycobacterial susceptibility relevant to selective TYK2 inhibition in tuberculosis-endemic settings [14–17]. Recent phenotypic profiling of 17,777 GenomeIndia participants across 81 ethnicities (Mondal et al., 2026) [18] confirmed that ethnolinguistic identity explains 7.4% additional phenotypic variance beyond state boundaries, alongside marked environmental plasticity in transaminases and red-cell indices.

We therefore performed a two-arm investigation across eight therapeutic targets—incretin/metabolic (*GLP1R*, *GIPR*, *SLC5A2*), hepatic/MASLD (*PNPLA3*, *HSD17B13*), and inflammatory/JAK-STAT (*IL6R*, *TYK2*, *JAK2*)—plus three erythrocytic HbA_1c_ negative controls (*TMPRSS6*, *HFE*, *G6PD*). Arm 1 integrates European discovery *cis*-MR, multi-signal colocalisation, zero- or minimal-UKB external replication, correlated-variant cisMR-cML-DP, South Asian replication, and erythrocytic HbA_1c_ partitioning; Arm 2 audits allele-frequency transferability, 83-subpopulation stratification across 9,768 GenomeIndia whole genomes [19], calibrated Wahlund homozygosity inflation [20], and *cis*-LD tag decay [21]. This is Study 2 of our three-part GenomeIndia multi-ancestry translational MR series (complementing Study 1 on *LPA*/*PCSK9* lipids and Study 3 on clinical biochemistry and erythrocytic HbA_1c_ diagnostics).

## 2. Methods

### 2.1 Study Design and Target Selection

Eight clinical or investigational targets (*GLP1R*, *GIPR*, *SLC5A2*, *PNPLA3*, *HSD17B13*, *IL6R*, *TYK2*, *JAK2*) and three erythrocytic HbA_1c_ controls (*TMPRSS6*, *HFE*, *G6PD*) [6, 7] were evaluated within GRCh38.p14 [22] *cis*-windows (±100–250 kb; Supplementary Table S1) in accordance with STROBE-MR guidelines [4] (20-item checklist in Supplementary Table S9).

### 2.2 Arm 1: Multi-Ancestry *Cis*-MR, Multi-Signal Colocalisation, and cisMR-cML-DP

In European (EUR) discovery, *cis*-instruments (*P* < 5 × 10^−8^, *F* > 10; Supplementary Table S8) were selected from inverse-rank-normalised (1-SD) biomarker GWAS: HbA_1c_ (*GLP1R*, *GIPR*, *SLC5A2*), alanine aminotransferase (ALT; *PNPLA3*, *HSD17B13*), soluble IL-6 receptor pQTL (*IL6R*), white blood cell count (WBC; *TYK2*—an estimand distinct from CRP), and platelet count (*JAK2*). Because downstream biomarkers proxy genetic locus perturbation rather than direct pharmacological dose or tissue eQTL/pQTL expression, estimates represent per-1-SD biomarker-scaled *cis*-locus effects. Primary analyses used TwoSampleMR [5] in R [23] with stringent LD clumping (*r*^2^ < 0.001, 1000 Genomes EUR [21]), LD-adjusted IVW (*r*^2^ < 0.10), weighted median, MR-Egger (≥3 SNPs), and diagnostic Steiger directionality testing (retaining and reporting non-passing rows) (Supplementary Table S10), excluding ambiguous palindromic SNPs (EAF 0.42–0.58). Summary statistics were drawn from the NHGRI-EBI GWAS Catalog [24], UK Biobank [25], UKB-PPP [26], FinnGen [27], CARDIoGRAMplusC4D [28], GIGASTROKE [29], and Ghodsian et al. [30] across cardiometabolic, hepatic, renal, autoimmune, and infectious endpoints (full release, unit, and overlap metadata in Supplementary Table S12D). Partial UK Biobank overlap in discovery pairs (mitigated by mean *F* = 42.1–3,692.9) was addressed via zero- or minimal-UKB external replication tracks (0% UKB: FinnGen R13, Anstee biopsy-proven MASLD [31], Wuttke CKDGen CKD/eGFR [32], and Genes & Health SAS creatinine; minimal ∼2% UKB: Ishigaki RA). Estimates were oriented to biomarker-lowering alleles (or sIL-6R–raising alleles for *IL6R* blockade) with Benjamini–Hochberg FDR < 0.05.

South Asian (SAS) evaluation in Pan-UK Biobank (*N* ≈ 8,849) [33] projected EUR instruments and built *de novo* SAS *IL6R* pQTLs, quantifying heterogeneity via Cochran’s *Q*_anc_ (*P*_het_) and *I*^2^_anc_; given smaller SAS case counts, wide intervals are interpreted as directional consistency. Shared causal architecture was tested across ±250 kb using single-signal coloc.abf [34] and LD-aware multi-signal coloc.susie [35] (*p*_12_ = 10^−6^, 10^−5^ [primary], 10^−4^) under uniform thresholds: PP_H4_ ≥ 0.80 strong, 0.50 ≤ PP_H4_ < 0.80 moderate, and PP_H3_ ≥ 0.80 distinct signals. To guard against correlated *cis*-pleiotropy on zero- or minimal-UKB outcomes, we ran cisMR-cML-DP (Lin & Pan 2024; B = 100 perturbations, 10 random starts) [36] alongside cisMR-cML-BIC and GIVW-X on GCTA-COJO union sets (±500 kb default; ±100 kb for GIPR/PNPLA3; P < 5 × 10−6, |CX| ≥ 3, κ(R) = 1.43–12.74).

### 2.3 Erythrocytic HbA_1c_ Sensitivity Partitioning

All *GLP1R*, *GIPR*, and *SLC5A2 cis*-HbA_1c_ instruments (*r*^2^ < 0.10) were screened against EUR MCH, MCV, and RBC GWAS in an analytical sensitivity procedure (not prospectively preregistered) partitioning instruments into All-HbA_1c_ (unfiltered), Glycemic-Pure (excluding erythrocytic *P* < 5 × 10^−8^), and Glycemic-Strict (*P* < 1 × 10^−5^), benchmarked against a 28-test Bonferroni threshold (4 outcomes × 7 locus/tier combinations in Supplementary Table S4; *P* < 1.79 × 10^−3^) and erythrocytic controls (*TMPRSS6*, *HFE*, *G6PD*).

### 2.4 Arm 2: 83-Subpopulation GenomeIndia Audit, Calibrated Wahlund Bootstrap, and Ecological Concordance

We audited allele frequencies across 9,768 GenomeIndia genomes spanning 83 subpopulations [19] (coded XX_YYY_N_MM: linguistic family IE/DR/AA/TB/CAO, biogeographic region YYY, 1 tribal / 2 non-tribal, index MM) alongside gnomAD v4 NFE/SAS [37, 38] in Python [39]; X-linked *G6PD* was evaluated in gnomAD v4 only. We computed Hudson’s *F*_ST_ [40], popmax frequencies, EUR-to-SAS *cis*-LD tag retention [21], and Wahlund homozygosity inflation [20] for functional sentinels and Ensembl VEP [41] / LOFTEE [37] high-confidence predicted loss-of-function (HC pLoF) burdens. Primary Wahlund inference used allele-number-weighted (an_weighted) estimation across an inferred 19,372 chromosome-equivalent denominator under a minimum-non-zero-AF singleton assumption (1/min_AF; 83-subpopulation release, inference conditional on this assumption; equal-subpopulation weighting as sensitivity) with *B* = 2,000 parametric binomial replicates (seed 42; one-sided upper-tail exceedance proportion *P* = *k* / *B*_valid_, where *k* = count(*W*_sim_ ≥ *W*_obs_) after excluding degenerate zero-allele draws, *k* = 0 (*B*_valid_ = 2,000) as *P* < 1/*B*_valid_ = 0.0005; plus-one correction shifts *P* by ≤0.0006 with zero α = 0.05 changes). Non-callable singleton-only genes were flagged rather than zero-imputed; between-population dispersion (*F*_ST_) is distinct from within-population inbreeding (*F*_IS_), and squared summed pLoF frequencies represent model-projected biallelic burden rather than phased clinical knockouts. For ecological context, subpopulation medians for ALT (*N* = 16,639), HbA_1c_ (*N* = 13,169), and MCH (*N* = 12,316) were queried from the GenomeIndia Phenotypes resource (https://ibdc.dbt.gov.in/gipheno/; Mondal et al., 2026) [18]. A concise clinician glossary of these four genetic metrics is provided in Supporting Information.

### 2.5 Ethics Statement

This secondary analysis of de-identified public summary-level data was granted formal exemption by the Institutional Ethics Committee (IEC), AIIMS Kalyani (IEC/AIIMS/Kalyani/Certificate/2026/264, dated 14 December 2026) under ICMR National Ethical Guidelines (2017) [42].

## 3. Results

### 3.1 Multi-Ancestry Drug-Target *Cis*-MR, Multi-Signal Colocalisation, and Zero-UKB Replication

EUR discovery identified 18 FDR-significant target–outcome associations across the eight loci (mean *F* = 42.1–3,692.9; **Figure 1**, **Table 1**; full sensitivity estimators in Supplementary Table S10). Within incretin targets, HbA_1c_-lowering *GLP1R* (rs10305420, *F* = 42.1) was associated with lower T2D and HF risk and nominal CKD protection (*P* = 0.016, FDR = 0.077; 6-SNP LD-adjusted IVW *P* = 0.111), while CAD showed distinct causal signals (PP_H3_ = 1.00). *GIPR* (rs10426693, *F* = 152.6) showed strong EUR protection against T2D and ALT alongside nominal MASLD (*P* = 0.029) and an uncolocalised CAD signal (PP_H3_ = 1.00), with directionally consistent SAS T2D protection (*P*_het_ = 0.273, *I*^2^_anc_ = 16.8%; **Table 1**) but an unstable sparse-case SAS CKD estimate (6-SNP LD-adjusted IVW null, *P* = 0.260; Supplementary Table S2).

**Figure 1.**
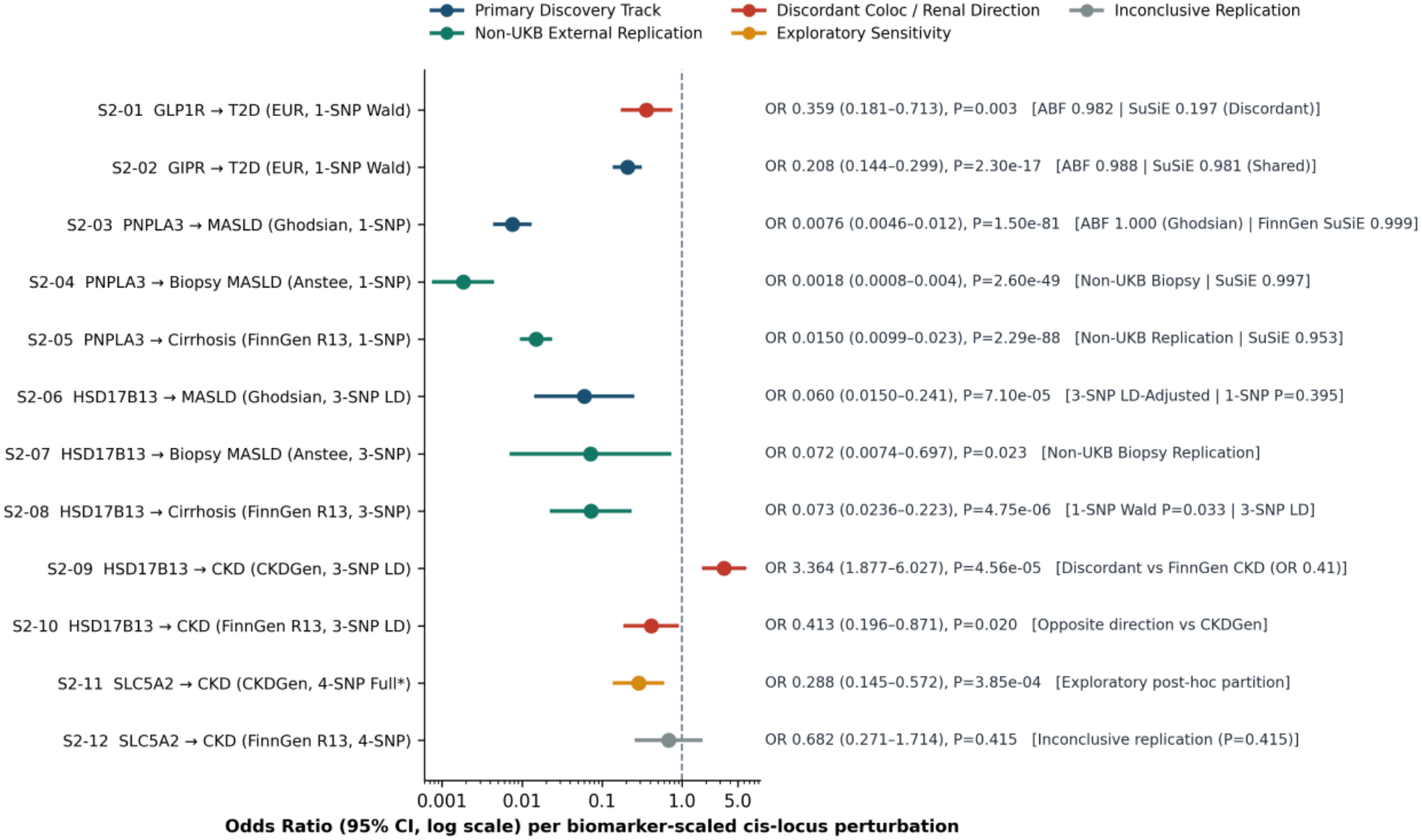
Reconciled Multi-Ancestry Drug-Target Cis-MR and External Replication (S2-01 to S2-12). Forest plot generated directly from study2_arm1_mr_results.csv and non-overlapping replication tables (Anstee biopsy MASLD, FinnGen R13 cirrhosis/CKD), displaying exact Analysis IDs, primary discovery estimates (*GLP1R* OR 0.359, *GIPR* OR 0.208, *PNPLA3* Ghodsian OR 0.0076, *HSD17B13* Ghodsian 3-SNP LD-adjusted OR 0.060), method-labelled coloc.abf vs. coloc.susie discordance (*GLP1R*), discordant *HSD17B13 CKD directions (CKDGen 3.364 vs. FinnGen R13 0.413)*, and exploratory *SLC5A2* 4-SNP CKD sensitivity.

| **Target** | **Ancestry / Strategy** | **Outcome** | **n SNPs (Mean F)** | **OR or *β* (95% CI)** | ***P* Value (FDR)** | **PP<sub>H4</sub> / PP<sub>H3</sub>** |
|---|---|---|---|---|---|---|
| *GLP1R* | EUR Discovery | Type 2 Diabetes | 1 (42.1) | OR 0.36 (0.18–0.71) | 3.42×10<sup>−3</sup> (0.020) | 0.98 / 0.02 |
| *GLP1R* | EUR Discovery | Heart Failure | 1 (42.1) | OR 0.23 (0.09–0.60) | 2.59×10<sup>−3</sup> (0.017) | — |
| *GIPR* | EUR Discovery | Type 2 Diabetes | 1 (152.6) | OR 0.21 (0.14–0.30) | 2.30×10<sup>−17</sup> (6.66×10<sup>−16</sup>) | 0.99 / 0.01 |
| *GIPR* | SAS (EUR-proj.) | Type 2 Diabetes | 1 (152.6) | OR 0.047 (0.003–0.65) | 0.023 (0.297) | — |
| *GIPR* | EUR Discovery | Coronary Artery Disease | 1 (152.6) | OR 0.57 (0.41–0.79) | 5.83×10<sup>−4</sup> (4.83×10<sup>−3</sup>) | 0.00 / 1.00 |
| *GIPR* | EUR Discovery | ALT | 1 (152.6) | *β* −0.44 (−0.59 to −0.30) | 3.87×10<sup>−9</sup> (7.48×10<sup>−8</sup>) | 0.98 / 0.02 |
| *PNPLA3* | EUR Discovery | MASLD | 1 (1154.6) | OR 0.0076 (0.005–0.012) | 1.50×10<sup>−81</sup> (8.72×10<sup>−80</sup>) | 1.00 / 0.00 |
| *PNPLA3* | EUR Discovery | Coronary Artery Disease | 1 (1154.6) | OR 1.31 (1.16–1.47) | 1.37×10<sup>−5</sup> (1.59×10<sup>−4</sup>) | 0.97 / 0.01 |
| *PNPLA3* | SAS (EUR-proj.) | Coronary Artery Disease | 3 (417.7) | OR 3.47 (1.05–11.52) | 0.042 (0.424) | — |
| *HSD17B13* | EUR (r<sup>2</sup><0.10) | MASLD | 3 (57.7) | OR 0.060 (0.015–0.24) | 7.10×10<sup>−5</sup> (5.05×10<sup>−4</sup>) | 0.97 / 0.03 |
| *HSD17B13* | EUR (r<sup>2</sup><0.10) | Chronic Kidney Disease | 3 (57.7) | OR 3.36 (1.88–6.03) | 4.56×10<sup>−5</sup> (4.17×10<sup>−4</sup>) | 0.07 / 0.25 |
| *IL6R* | EUR Discovery | C-Reactive Protein | 4 (3692.9) | *β* −0.053 (−0.074 to −0.032) | 6.67×10<sup>−7</sup> (9.67×10<sup>−6</sup>) | 1.00 / 0.00 |
| *IL6R* | SAS (*De novo*) | C-Reactive Protein | 1 (507.3) | *β* −0.090 (−0.117 to −0.064) | 4.09×10<sup>−11</sup> (4.50×10<sup>−10</sup>) | 0.95 / 0.05 |
| *IL6R* | EUR Discovery | Pneumonia | 4 (3692.9) | OR 1.02 (1.01–1.03) | 5.26×10<sup>−4</sup> (4.83×10<sup>−3</sup>) | — |

In the hepatic class, ALT-lowering *PNPLA3* (rs3747207, *F* = 1,154.6, tagging rs738409 p.Ile148Met) showed strong EUR MASLD protection paired with a colocalised increase in EUR CAD risk (PP_H4_ = 0.97) and a directionally consistent, imprecisely estimated SAS CAD signal (*P*_het_ = 0.112, *I*^2^_anc_ = 60.4%; **Table 1**). Conversely, ALT-lowering *HSD17B13* (*r*^2^ < 0.10) showed colocalised MASLD protection with neutral CAD (OR = 1.04, *P* = 0.804) and an uncolocalised CKDGen CKD signal (PP_H4_ = 0.07). In the inflammatory class, *de novo* SAS *IL6R* pQTLs (rs12133641, *F* = 507.3) replicated CRP lowering (*P*_het_ = 0.030 reflecting a steeper SAS per-SD slope), while EUR *IL6R* colocalised with RA (PP_H4_ = 0.96) and T2D (PP_H4_ = 0.97) and showed moderate colocalisation with increased pneumonia risk (PP_H4_ = 0.56) without altering TB risk (*P* = 0.565). WBC-proxied *TYK2* and platelet-proxied *JAK2* showed distinct causal signals from RA and T2D (PP_H3_ ≥ 0.88). Two diagnostic exceptions emerged (Supplementary Table S10B): *IL6R* → CRP had a nominally non-zero MR-Egger intercept (*P* = 0.022), and *PNPLA3* SAS → ALT had a 33% Steiger pass rate.

Multi-signal coloc.susie (*p*_12_ = 10^−5^) and zero- or minimal-UKB external replication (Supplementary Table S12; 835 harmonised SNP–outcome rows) refined these signals (**Figure 1**). *PNPLA3* strongly colocalised with FinnGen R13 MASLD (PP_H4_ = 0.999), Anstee biopsy-proven MASLD (0.997; rs3747207/rs738409, *r*^2^ = 0.983), FinnGen R13 cirrhosis (0.953), and MRI-PDFF liver fat (0.989), replicating with large protective effects on biopsy MASLD (OR = 0.0018, *P* = 2.60 × 10^−49^), cirrhosis (OR = 0.0150, *P* = 2.29 × 10^−88^), and MRI-PDFF (*β* = −1.99, *P* = 1.92 × 10^−77^) plus a modest Wuttke eGFR increase (*β* = +0.0109, *P* = 0.015). *HSD17B13* achieved coloc.susie PP_H4_ = 0.973 with FinnGen R13 MASLD (coloc.abf 0.923 with Anstee) and protected against biopsy MASLD (3-SNP correlated-IVW OR = 0.072, 95% CI 0.007–0.697, *P* = 0.023) and FinnGen R13 cirrhosis (1-SNP Wald OR = 0.057, *P* = 0.033; 3-SNP LD-adjusted OR = 0.073, *P* = 4.75 × 10^−6^), whereas no clear MRI-PDFF association was detected (*β* =−0.133, 95% CI −0.486 to +0.219, *P* = 0.458); this pattern is compatible with phenotype-specific hepatic effects without alone proving a fibrosis-only mechanism. *HSD17B13* renal directions were discordant— discovery CKDGen CKD OR = 3.364 (*P* = 4.56 × 10^−5^) versus zero-UKB FinnGen R13 CKD OR = 0.413 (95% CI 0.196–0.871, *P* = 0.020) and eGFR *β* = −0.0293 (*P* = 0.0065)—precluding a unified renal claim. For incretin and inflammatory targets, coloc.susie supported *GIPR*–T2D (PP_H4_ = 0.981), *IL6R*–CRP EUR (1.000), *IL6R*–RA EUR (0.994), and *IL6R*–CRP SAS (0.954), confirmed distinct signals for *IL6R*–CAD (PP_H3_ = 0.964), and exposed model sensitivity at *GLP1R*–FinnGen R13 T2D (coloc.abf PP_H4_ = 0.982 vs. coloc.susie PP_H4_ = 0.197, PP_H3_ = 0.765 at *p*_12_ = 10^−5^; PP_H4_ = 0.710 at *p*_12_ = 10^−4^), warranting caution rather than an unqualified colocalisation claim.

Among six zero- or minimal-UKB pairs meeting the |*C*_X_| ≥ 3 requirement for cisMR-cML-DP (Ishigaki RA ∼2% UKB; all others 0% UKB) (*GIPR*–T2D and *SLC5A2*–FinnGen CKD had |*C*_X_| = 2; Supplementary Table S12E) [36], four confirmed primary associations without plurality violation: *GLP1R*–FinnGen R13 T2D (OR = 0.304, 95% CI 0.119–0.777, *P* = 0.0128; *m* = 6, *k*_invalid_ = 0), *IL6R*–Ishigaki RA (OR = 0.890, 95% CI 0.847–0.936, *P* = 4.95 × 10^−6^; *m* = 9, 1 invalid SNP rs6689306), *PNPLA3*–Anstee biopsy MASLD (OR = 0.0021, 95% CI 0.0009–0.0051, *P* = 1.01 × 10^−41^; *m* = 6, *k*_invalid_ = 0), and *PNPLA3*–FinnGen R13 MASLD (OR = 0.054, 95% CI 0.004–0.819, *P* = 0.035; *m* = 8, *k*_invalid_ = 3—noting that the primary discovery tag rs3747207 was classified among the invalid variants in this FinnGen model, reflecting material model/source dependence). By contrast, *PNPLA3*–FinnGen R13 cirrhosis (OR = 0.028, 95% CI 0.004– 0.190, *P* = 2.53 × 10^−4^; *m* = 12) flagged *k*_invalid_ = 7 > *m*/2 under BIC, invoking a formal plurality caveat despite concordant BIC/DP estimates, and *SLC5A2*–Wuttke CKD (*m* = 3, *k*_invalid_ = 0) was estimator-dependent (cisMR-cML-BIC OR = 0.595, *P* = 0.041; GIVW-X *P* = 0.042; cisMR-cML-DP OR = 0.606, 95% CI 0.329–1.114, *P* = 0.107), supporting a suggestive rather than definitive classification.

### 3.2 Erythrocytic HbA_1c_ Partitioning and *SLC5A2* Renal Evaluation

*GLP1R* (6 SNPs) was free of erythrocytic associations, whereas *SLC5A2* rs8050500 reached genome-wide significance for MCH (*P* = 2.22 × 10^−10^) and suggestive significance for MCV (*P* = 9.42 × 10^−8^). In discovery Wuttke CKDGen CKD (0% UKB overlap) [32], unfiltered All-HbA_1c_ (5 SNPs, mean *F* = 65.0) was null (OR = 0.583, 95% CI 0.277–1.230, *P* = 0.157, *Q*_pval_ = 0.055; **Figure 2**). Excluding rs8050500 (Glycemic-Pure / Glycemic-Strict, 4 SNPs, mean *F* = 39.8) eliminated heterogeneity (*Q*_pval_ = 0.810) and unmasked CKD protection (OR = 0.288, 95% CI 0.145–0.572, *P* = 3.85 × 10^−4^; Bonferroni *P* < 1.79 × 10^−3^), remaining stable across all four LD-aware correlated-IVW leave-one-out subsets (OR = 0.260–0.314, all *P* ≤ 0.0061). However, in separate FinnGen R13 CKD (*N*_eff_ = 55,922; MDE_80%_ = OR 3.74), the 4-SNP estimate was directionally consistent but inconclusive (OR = 0.682, 95% CI 0.271–1.714, *P* = 0.415), full 4-SNP eGFR was non-significant (*β* = +0.0280, *P* = 0.110; omitting rs45625038 yielded *β* = +0.0445, *P* = 0.0053), and outcome SuSiE returned no credible sets (coloc.abf PP_H4_ ≤ 0.007). Among erythrocytic controls, *TMPRSS6* (rs855791, *F* = 930.7) and *HFE* (8 SNPs, *F* = 230.9) shifted MCH/MCV (*P* < 10^−50^) while remaining null for T2D (*P* ≥ 0.172), whereas *G6PD* (rs7064040, *F* = 66.0) showed an apparent inverse association with EHR-diagnosed T2D (OR = 0.301, 95% CI 0.179–0.504, *P* = 5.21 × 10^−6^; Supplementary Table S4)—reflecting HbA_1c_ diagnostic ascertainment bias from haemolysis-shortened red-cell lifespan [6].

**Figure 2.**
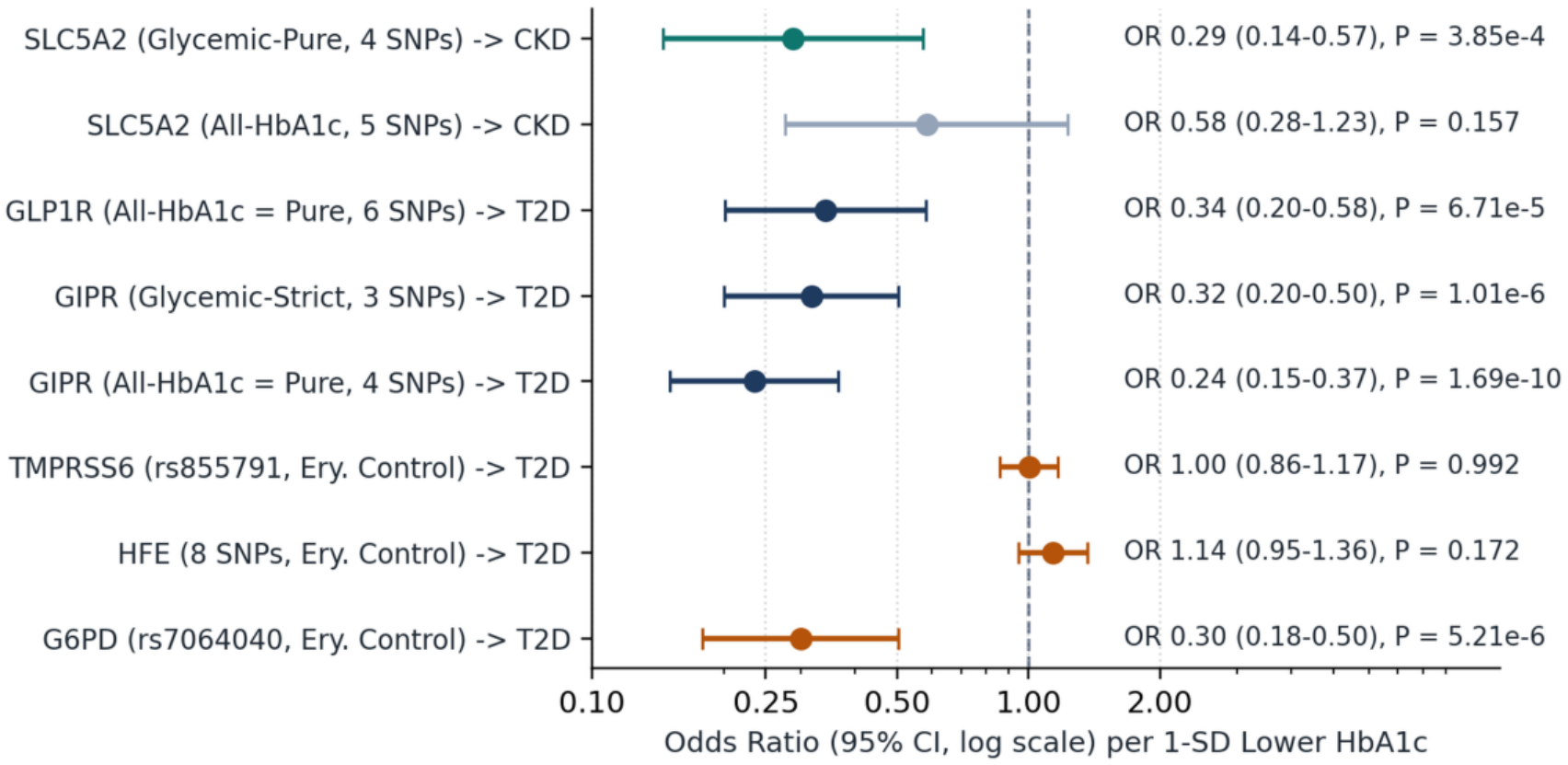
Erythrocytic HbA_1c_ Instrument Partitioning and Negative Controls. Comparison of standard versus glycaemic-pure *SLC5A2*, *GLP1R*, and *GIPR* instruments alongside erythrocytic control loci (*TMPRSS6*, *HFE*, *G6PD*) illustrating unmasking of *SLC5A2* CKD protection after removing rs8050500.

### 3.3 GenomeIndia Transferability and 83-Subpopulation Stratification

Pan-Indian allele frequencies across 9,768 GenomeIndia genomes closely tracked gnomAD v4 SAS but diverged substantially from EUR NFE (**Figure 3**, **Table 2**), most sharply at *GLP1R* rs6923761 (ΔAF =−0.225), *IL6R* rs2228145 (ΔAF = −0.136), and *TMPRSS6* rs855791 (ΔAF = −0.121). Across the 83 subpopulations (**Figure 4**, **Table 2**), moderate global *F*_ST_ masked stark regional peaks: *TYK2* rs34536443 was absent in 28/83 groups yet reached 2.91% (84.5 homozygotes/100,000; 9.3-fold above pan-Indian expectation) in DR_ECP_2_05 and 2.89% in IE_EPL_2_01; *PNPLA3* rs738409 peaked at 52.63% in TB_WHR_1_01; and *SLC5A2* rs8050500 (*F*_ST_ = 0.035) spanned 16.91%–64.86%.

**Figure 3.**
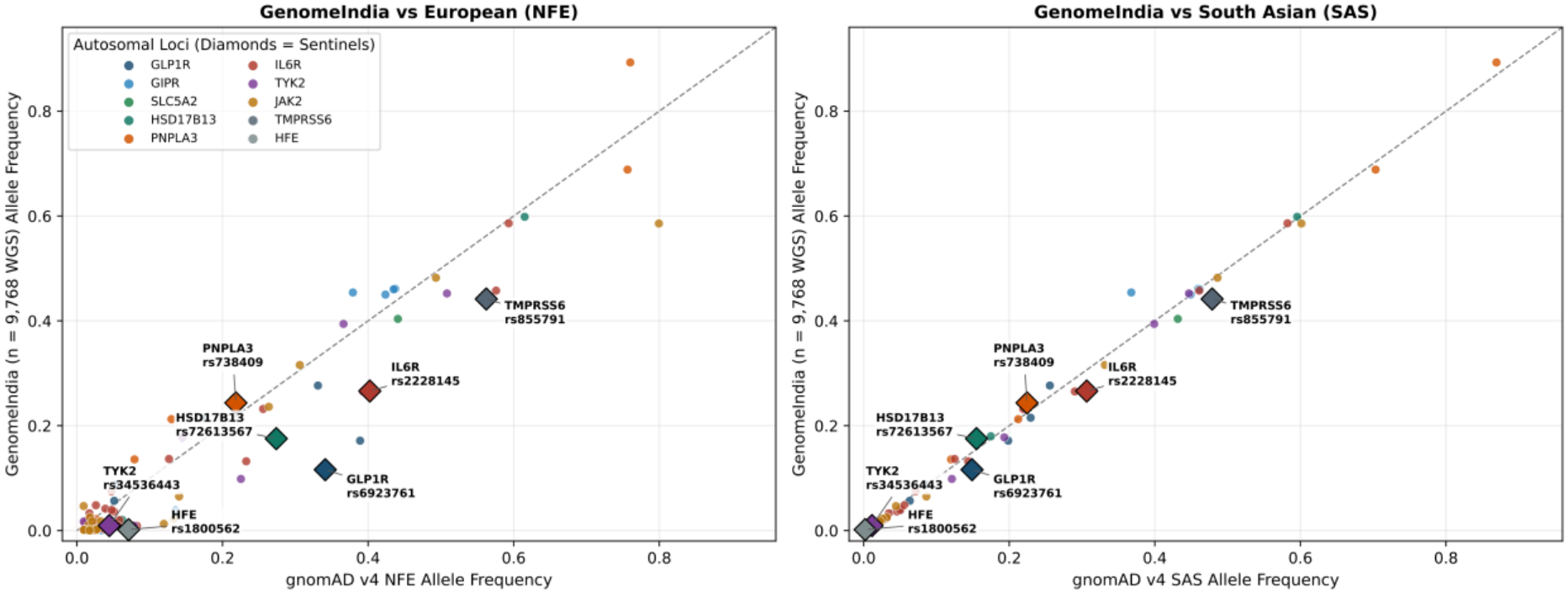
Pan-Indian Allele-Frequency Transferability Against gnomAD v4 References. Comparison of GenomeIndia (N = 9,768 WGS) allele frequencies against gnomAD v4 European (NFE, left) and South Asian (SAS, right) across ten autosomal loci.

**Figure 4.**
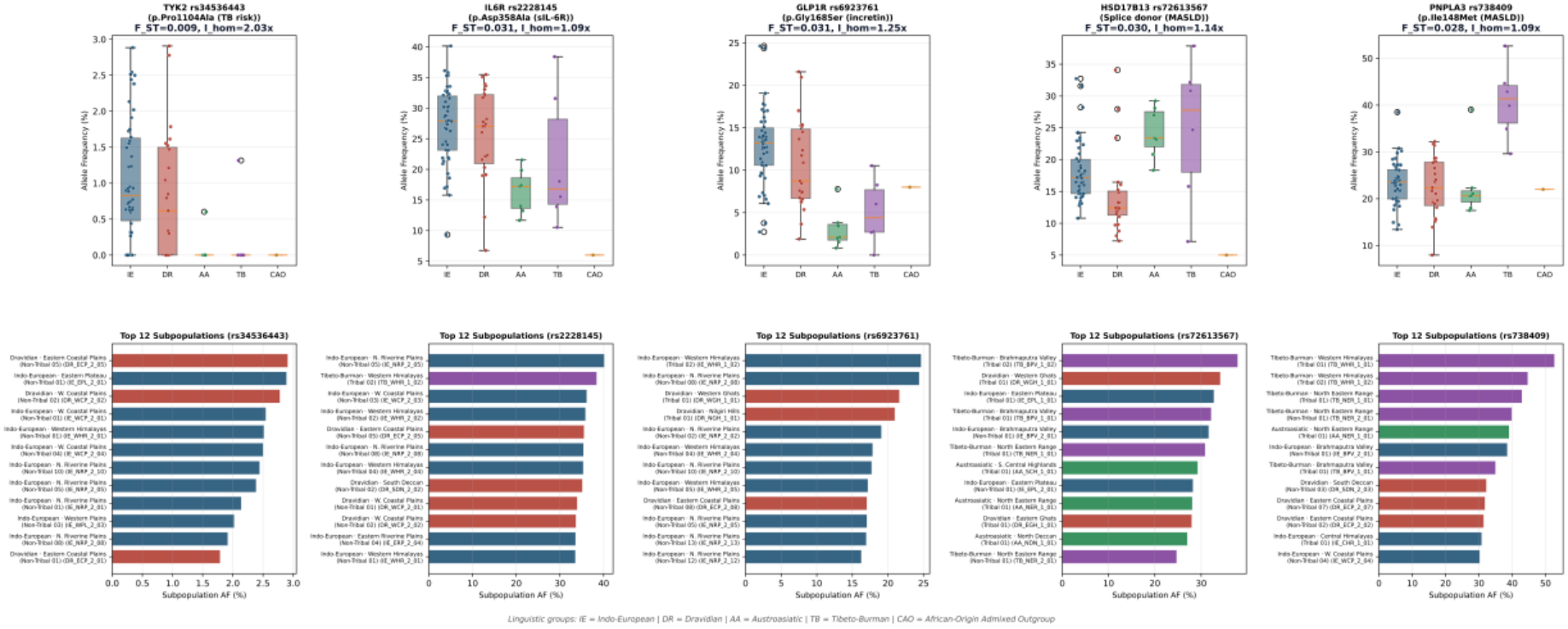
83-Subpopulation Stratification of Metabolic, Hepatic, and Immune Sentinels. Intra-India allele-frequency dispersion across linguistic groups (top) and top 12 subpopulations (bottom) for *TYK2 rs34536443, IL6R rs2228145, GLP1R rs6923761, HSD17B13 rs72613567, and PNPLA3 rs738409 (panel I_hom values display equal-subpopulation-weighted Wahlund ratios matching Table 2)*.

Note: *Equal-subpopulation-weighted Wahlund ratios across the 83 callable GenomeIndia subpopulations (matching *Figure 4* panel headers; matched mean q² baseline shown before the arrow). Primary allele-number-weighted (an_weighted) bootstrap inference for pLoF burdens is presented in Section 3.4 and Figure 5. For TYK2 rs34536443, peak DR_ECP_2_05 homozygosity (84.5/100k) is 9.3-fold above pan-Indian HWE (9.06/100k from pan-AF 0.952%), vs. the equal-weight matched baseline of 7.0/100k.

| **Locus / Variant** | **GI Pan-AF (NFE / SAS)** | **Hudson F<sub>ST</sub>** | **Wahlund Hom. Inflation** | **Peak Subpopulation (popmax)** | **Peak AF (Hom. / 100k)** |
|---|---|---|---|---|---|
| TYK2 rs34536443 | 0.0095 (0.0445 / 0.0115) | 0.0087 | 2.03× (7.0 → 14.1/100k)* | Dravidian Eastern Coastal Plains Non-Tribal 05 [DR_ECP_2_05] | 2.91% (84.5) |
| PNPLA3 rs738409 | 0.2435 (0.2184 / 0.2245) | 0.0281 | 1.09× (5,913 → 6,430/100k)* | Tibeto-Burman Western Himalayas Tribal 01 [TB_WHR_1_01] | 52.63% (27,699) |
| HSD17B13 rs72613567 | 0.1753 (0.2739 / 0.1550) | 0.0303 | 1.14× (3,198 → 3,642/100k)* | Tibeto-Burman Brahmaputra Valley Tribal 02 [TB_BPV_1_02] | 37.86% (14,334) |
| GLP1R rs6923761 | 0.1161 (0.3411 / 0.1489) | 0.0305 | 1.25× (1,167 → 1,462/100k)* | Indo-European Western Himalayas Tribal 02 [IE_WHR_1_02] | 24.63% (6,066) |
| IL6R rs2228145 | 0.2661 (0.4023 / 0.3065) | 0.0314 | 1.09× (6,374 → 6,967/100k)* | Indo-European Northern Riverine Plains Non-Tribal 05 [IE_NRP_2_05] | 40.14% (16,112) |
| TMPRSS6 rs855791 | 0.4417 (0.5623 / 0.4788) | 0.0333 | 1.04× (18,251 → 19,066/100k)* | Indo-European Western Coastal Plains Non-Tribal 03 [IE_WCP_2_03] | 64.51% (41,615) |
| HFE rs1800562 | 0.0018 (0.0710 / 0.0022) | 0.0075 | 5.15× (0.32 → 1.67/100k)* | Dravidian Western Ghats Tribal 02 [DR_WGH_1_02] | 2.03% (41.1) |

### 3.4 Calibrated Wahlund pLoF Enrichment, *Cis*-LD Decay, and Ecological Concordance

Matched-weight parametric bootstrapping (*B* = 2,000 across the inferred 19,372 chromosome-equivalent denominator; **Figure 5**, Supplementary Tables S5 and S12; singleton-only *GLP1R*, *JAK2*, *PNPLA3* and X-linked *G6PD* flagged non-callable) separated genuine founder enrichments from finite-sample variance. Under primary an_weighted estimation, significant above-null enrichment was confirmed for *GIPR* (2/8 callable HC pLoFs; **84.00×**, 95% CI 53.30–119.90 vs. null median 5.27×, *P* < 0.0005; equal-weight 63.44×, *P* < 0.0005; Hudson *F*_ST_ = 0.0765), driven by founder allele chr19:45670672:AGC>A reaching 10.27% AF (1,054.7 homozygotes/100,000) in AA_NER_1_01, and for *TMPRSS6* (2/6 callable HC pLoFs; **125.69×**, 95% CI 95.91–284.88 vs. null 17.11×, *P* = 0.0060; equal-weight 51.64×, *P* = 0.0392; chr22:37069093:C>T reaching 4.41% in DR_EGH_1_01). Conversely, ultra-rare callable burdens in *HFE* (1/1 pLoF; 122.61× vs. null 35.54×, *P* = 0.065), *IL6R* (1/1 pLoF; 65.89× vs. null 28.21×, *P* = 0.095), *SLC5A2* (2/7 pLoFs; 40.16× vs. null 20.97×, *P* = 0.159), *HSD17B13* (2/5 pLoFs; 27.64× vs. null 17.30×, *P* = 0.206), and *TYK2* (1/2 pLoF; 8.22× vs. null 7.23×, *P* = 0.337) did not exceed the empirical sampling-noise threshold. In 1000 Genomes *cis*-LD transferability, strong EUR tags (*r*^2^_EUR_ ≥ 0.80) were well retained in SAS at *GIPR* (100%), *HSD17B13* (93.3%), *IL6R* (89.2%), *GLP1R* (84.2%), *TYK2* (80.0%), and *SLC5A2* (66.7%), whereas *PNPLA3* suffered severe strong-tag decay (13.0% at *r*^2^_SAS_ ≥ 0.80; 47.8% at ≥ 0.50) and *JAK2* retained 36.8% (91.2% at ≥ 0.50).

**Figure 5.**
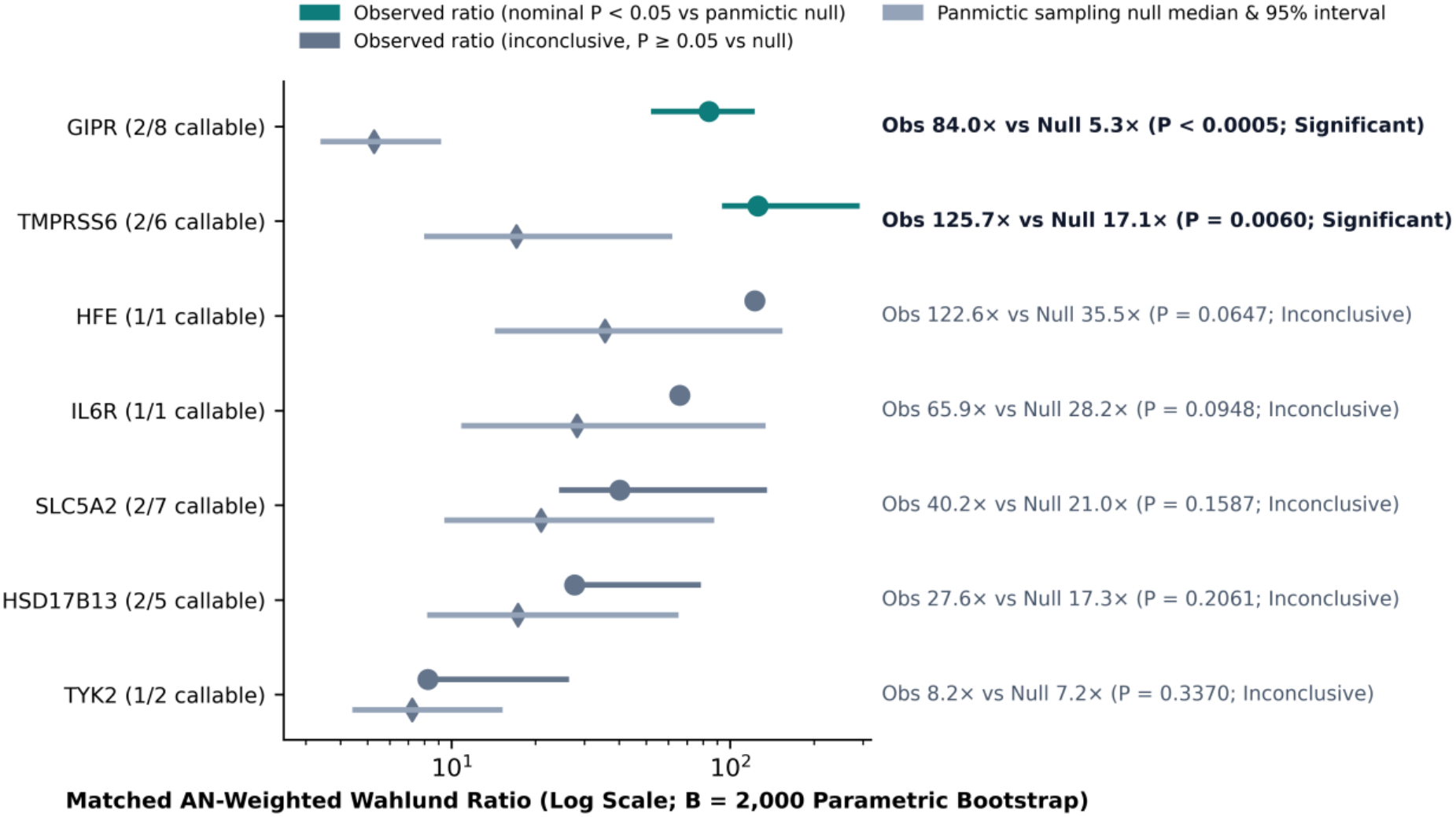
Calibrated Allele-Number-Weighted Wahlund Enrichment Across Study 2 Drug-Target Loci. Observed AN-weighted (inferred 19,372 chromosome-equivalent denominator across 83 GenomeIndia subpopulations) versus B = 2,000 parametric null Wahlund enrichment ratios, highlighting calibrated *IL6R* (P = 0.0948, inconclusive) alongside significant founder enrichments and equal-group sensitivity comparisons.

Cross-referencing sentinel allele frequencies with GenomeIndia Phenotypes medians [18] revealed a concordant MCH gradient (cohort median 28.5 pg): the lowest-MCH group (DR_EPL_1_02, 22.40 pg) ranked 81/83 for the MCH-raising *TMPRSS6* rs855791 allele (AF = 0.262), whereas the highest-MCH groups (IE_WHR_2_02 and IE_WHR_2_03, 30.60 pg) carried nearly double that frequency (0.472–0.507). Similarly, the lowest-ALT group (DR_NGH_1_02, 12.0 U/L) showed depleted *PNPLA3* rs738409 (0.155, rank 77/83), whereas peak-ALT (AA_SCH_1_01, 41.0 U/L) and peak-HbA_1c_ groups (TB_NER_1_01, DR_ECP_2_02, 6.00%) exhibited decoupling consistent with strong environmental plasticity alongside localized *PNPLA3*/*TMPRSS6* enrichment (full subpopulation summaries in Supporting Information).

## 4. Discussion

Integrating multi-ancestry drug-target *cis*-MR with 83-subpopulation Indian whole-genome architecture exposes blind spots in both European-centric target validation and clinical trial biomarker interpretation.

First, our erythrocytic HbA_1c_ partitioning framework highlights a practical pitfall for cardiometabolic MR and South Asian diabetes trials. At *SLC5A2*, a single erythrocytic variant (rs8050500, *P*_MCH_ = 2.22 × 10^−10^) obscured CKD protection under unfiltered HbA_1c_ instrumentation; excluding it unmasked a 71% lower CKD odds in Wuttke CKDGen (*P* = 3.85 × 10^−4^, stable across leave-one-out subsets), aligning directionally with SGLT2 inhibitor renal outcome trials [11], although inconclusive FinnGen R13 CKD (*P* = 0.415) and estimator-dependent cisMR-cML-DP (*P* = 0.107) warrant keeping this genetic signal classified as suggestive. Because rs8050500 and *TMPRSS6* rs855791 vary more than threefold across India (up to 64.5%–64.9%), trials relying solely on HbA_1c_ without red-cell indices or fasting glucose risk misclassifying glycaemic efficacy—as underscored by *G6PD* (rs7064040), where haemolysis-lowered HbA_1c_ produced an apparent inverse T2D association (OR = 0.301) characteristic of diagnostic ascertainment bias [6].

Second, hepatic MASLD targets exhibit divergent cardiometabolic profiles and proxy-scaling caveats. ALT-lowering *PNPLA3* variants (rs3747207/rs738409 [12]) strongly protected against biopsy-proven MASLD, cirrhosis, and MRI-PDFF liver fat (coloc.susie PP_H4_ = 0.95–1.00) but carried a colocalised CAD risk increase (EUR PP_H4_ = 0.97; directionally consistent in SAS despite 13.0% *cis*-LD strong-tag retention, because rs738409 remains common across India at 24.4% AF and 52.6% in TB_WHR_1_01). The extreme apparent MASLD odds ratio (0.0076 per 1-SD lower ALT) reflects non-linear ALT-steatosis scaling and EHR ascertainment inflation rather than >99% pharmacological risk reduction, reinforcing the need for liver eQTL/pQTL triangulation [43]. Conversely, *HSD17B13* showed colocalised MASLD and cirrhosis protection with neutral CAD [13] and no clear MRI-PDFF signal, while discordant renal directions across CKDGen and FinnGen R13 advise routine renal monitoring without implying an established nephrotoxic mechanism. For incretins, *GLP1R*–T2D was supported by zero-UKB cisMR-cML-DP (*k*_invalid_ = 0) despite coloc.abf/coloc.susie prior sensitivity, while *GIPR* combined strong EUR/SAS T2D support with a genuine Northeast Indian founder pLoF (chr19:45670672:AGC>A, 10.27% AF in AA_NER_1_01; calibrated Wahlund 84.00×), nominating a high-value recall-by-genotype cohort.

Third, our 83-subpopulation audit demonstrates why pan-Indian averages are insufficient for pharmacogenomic safety. Although *TYK2* rs34536443 (p.Pro1104Ala) appears rare nationally (0.95%), homozygosity—which impairs IL-23–dependent IFN-γ immunity and elevates severe tuberculosis risk [14]—reaches ∼85 per 100,000 in specific coastal Dravidian (DR_ECP_2_05) and eastern Indo-European (IE_EPL_2_01) groups, nearly tenfold above pan-Indian HWE. As selective TYK2 and JAK inhibitors expand in tuberculosis-endemic India [15, 16], targeted TB vigilance in higher-frequency subgroups is warranted. Ecological concordance with GenomeIndia Phenotypes [18] further reinforces *TMPRSS6*-driven MCH stratification alongside environmental plasticity in transaminases, supporting population-specific Indian clinical reference intervals.

Key limitations include modest Pan-UK Biobank SAS power (*N* ≈ 8,849, restricting several SAS comparisons to directional consistency), reliance on downstream biomarker proxies rather than tissue-specific eQTLs/pQTLs [43], estimator sensitivity in small-instrument subsets [44] (such as *SLC5A2*–CKD and the *PNPLA3*–cirrhosis BIC plurality flag), absence of chromosome X (*G6PD*) from GenomeIndia v1, and aggregate ecological medians precluding individual-level regression. Future work should prioritise ancestry-matched Indian eQTL/pQTL fine-mapping, glucose- versus HbA_1c_-defined T2D triangulation at *G6PD*, and recall-by-genotype deep phenotyping of *GIPR* pLoF carriers in Northeast India.

## 5. Conclusions

Zero- or minimal-UKB multi-signal *cis*-MR supports protective target associations for *PNPLA3* against biopsy-proven MASLD (OR 0.0021, *P* = 1.01 × 10^−41^) and cirrhosis (with a BIC plurality caveat), *IL6R* against rheumatoid arthritis (OR 0.890, *P* = 4.95 × 10^−6^), and *GLP1R* against type 2 diabetes (OR 0.304, *P* = 0.0128; tempered by coloc.susie prior sensitivity), while clarifying suggestive *SLC5A2*–CKD evidence and discordant *HSD17B13* renal directions. Across 9,768 GenomeIndia genomes, 83-subpopulation auditing reveals sharp heterogeneity in cardiometabolic, hepatic, and immune sentinels—including nearly tenfold-above-HWE *TYK2* rs34536443 homozygosity in coastal Dravidian and eastern Indo-European groups—supporting erythrocytic HbA_1c_ screening and subgroup pharmacogenomic vigilance in South Asia.

## Declarations

### Ethics Approval and Consent to Participate

Exemption from Ethics Committee review was granted by the Institutional Ethics Committee (IEC), All India Institute of Medical Sciences (AIIMS) Kalyani (IEC Reference No.: IEC/AIIMS/Kalyani/Certificate/2026/264, dated 14 December 2026), in accordance with ICMR National Ethical Guidelines for Biomedical and Health Research Involving Human Participants (2017) [42], under which secondary analysis of anonymized public summary data is exempt from individual informed consent.

### Data and Code Availability

External replication datasets were retrieved from the NHGRI-EBI GWAS Catalog (Wuttke et al. CKDGen GCST008065/GCST008059 [32], Anstee et al. European NAFLD Registry GCST90011885 [31], UKB MRI-PDFF GCST90566817, and Genes & Health GCST90448603) and FinnGen Release 13, with gene/protein reference annotations from Ensembl GRCh38, gnomAD v4, and UniProtKB (CC BY 4.0). All GWAS summary statistics used in Arm 1 are publicly available via the GWAS Catalog, FinnGen, and Pan-UK Biobank. GenomeIndia v1 83-subpopulation allele frequency data are available through the GenomeIndia Data Portal, and aggregate phenotypic summaries via the GenomeIndia Phenotypes resource (https://ibdc.dbt.gov.in/gipheno/). Complete reproducible R and Python analysis pipelines are publicly available on GitHub (https://github.com/atanubiochem-stack/multiancestry-mr-genomeindia-incretin-jakstat-masld) and Zenodo (https://doi.org/10.5281/zenodo.25404937).

### Author Contributions

AKD (Additional Professor; ORCID: 0000-0002-8413-3454) conceived and supervised the study, validated clinical and public health interpretations, and revised the manuscript. SM (Academic Junior Resident) curated GWAS and GenomeIndia datasets, executed statistical MR, colocalisation, and Wahlund analyses, generated figures, and drafted the manuscript. Both authors approved the final manuscript.

### Declaration of Generative AI and AI-Assisted Technologies in the Writing Process

During the preparation of this manuscript, the authors used generative AI tools (Google Gemini) for language polishing and document formatting; all statistical analyses, biological interpretations, and numerical verification were performed and verified independently by the authors.

## Supporting information

STROBE MR Checklist

---

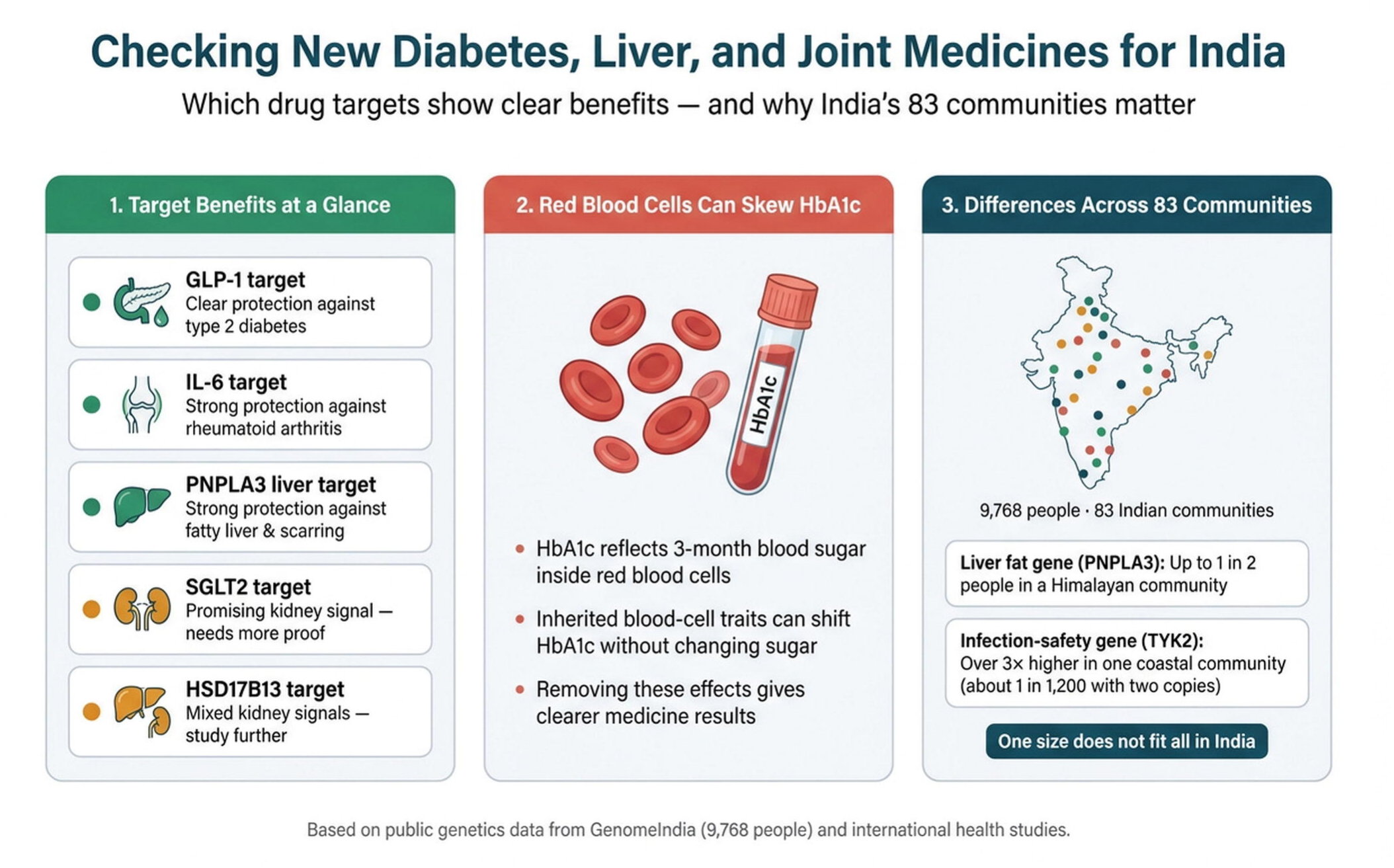

## References

1. Anjana RM, Unnikrishnan R, Deepa M, et al. Metabolic non-communicable disease health report of India: the ICMR-INDIAB national cross-sectional study (ICMR-INDIAB-17). Lancet Diabetes Endocrinol. 2023;11(7):474–489. doi:10.1016/S2213-8587(23)00119-5

2. Shalimar, Elhence A, Bansal B, et al. Prevalence of non-alcoholic fatty liver disease in India: a systematic review and meta-analysis. J Clin Exp Hepatol. 2022;12(3):818–829. doi:10.1016/j.jceh.2021.11.010

3. Martin AR, Kanai M, Kamatani Y, Okada Y, Neale BM, Daly MJ. Clinical use of current polygenic risk scores may exacerbate health disparities. Nat Genet. 2019;51(4):584–591. doi:10.1038/s41588-019-0379-x

4. Skrivankova VW, Richmond RC, Woolf BAR, et al. Strengthening the Reporting of Observational Studies in Epidemiology Using Mendelian Randomization: The STROBE-MR Statement. JAMA. 2021;326(16):1614–1621. doi:10.1001/jama.2021.18236

5. Hemani G, Zheng J, Elsworth B, et al. The MR-Base platform supports systematic causal inference across the human phenome (TwoSampleMR). eLife. 2018;7:e34408. doi:10.7554/eLife.34408

6. Wheeler E, Leong A, Liu CT, et al. Impact of common genetic determinants of hemoglobin A1c on type 2 diabetes risk and diagnosis in ancestrally diverse populations. PLoS Med. 2017;14(9):e1002383. doi:10.1371/journal.pmed.1002383

7. Sarnowski C, Leong A, Raffield LM, et al. Impact of rare and common genetic variants on diabetes diagnosis by hemoglobin A1c in multi-ancestry cohorts. Am J Hum Genet. 2019;105(4):706–718. doi:10.1016/j.ajhg.2019.08.010

8. Chambers JC, Zhang W, Li Y, et al. Genome-wide association study identifies variants in *TMPRSS6* associated with hemoglobin levels. Nat Genet. 2009;41(11):1170–1172. doi:10.1038/ng.462

9. Lincoff AM, Brown-Frandsen K, Colhoun HM, et al. Semaglutide and cardiovascular outcomes in obesity without diabetes (SELECT). N Engl J Med. 2023;389(24):2221–2232. doi:10.1056/NEJMoa2307563

10. Jastreboff AM, Aronne LJ, Ahmad NN, et al. Tirzepatide once weekly for the treatment of obesity (SURMOUNT-1). N Engl J Med. 2022;387(3):205–216. doi:10.1056/NEJMoa2206038

11. Zinman B, Wanner C, Lachin JM, et al. Empagliflozin, cardiovascular outcomes, and mortality in type 2 diabetes (EMPA-REG OUTCOME). N Engl J Med. 2015;373(22):2117–2128. doi:10.1056/NEJMoa1504720

12. Romeo S, Kozlitina J, Xing C, et al. Genetic variation in *PNPLA3* confers susceptibility to nonalcoholic fatty liver disease. Nat Genet. 2008;40(12):1461–1465. doi:10.1038/ng.257

13. Abul-Husn NS, Cheng X, Li AH, et al. A protein-truncating *HSD17B13* variant and protection from chronic liver disease. N Engl J Med. 2018;378(12):1096–1106. doi:10.1056/NEJMoa1712191

14. Boisson-Dupuis S, Ramirez-Alejo N, Li Z, et al. Tuberculosis and impaired IL-23-dependent IFN-γ immunity in humans homozygous for a common *TYK2* missense variant. Sci Immunol. 2018;3(30):eaau8714. doi:10.1126/sciimmunol.aau8714

15. Armstrong AW, Gooderham M, Warren RB, et al. Deucravacitinib versus placebo and apremilast in moderate to severe plaque psoriasis: efficacy and safety results from the 52-week, randomized, double-blinded, placebo-controlled phase 3 POETYK PSO-1 trial. J Am Acad Dermatol. 2023;88(1):29–39. doi:10.1016/j.jaad.2022.07.002

16. Ytterberg SR, Bhatt DL, Mikuls TR, et al. Cardiovascular and cancer risk with tofacitinib in rheumatoid arthritis (ORAL Surveillance). N Engl J Med. 2022;386(4):316–326. doi:10.1056/NEJMoa2109927

17. Ridker PM, Everett BM, Thuren T, et al. Antiinflammatory therapy with canakinumab for atherosclerotic disease (CANTOS). N Engl J Med. 2017;377(12):1119–1131. doi:10.1056/NEJMoa1707914

18. Mondal D, Bhattacharyya C, Shekhawat DS, et al. Capturing India’s phenotypic diversity: Health insights from the GenomeIndia project. medRxiv. 2026. doi:10.64898/2026.04.01.26349926 (GenomeIndia Phenotypes Dashboard: https://ibdc.dbt.gov.in/gipheno/)

19. Bhattacharyya C, Subramanian K, Uppili B, et al.; GenomeIndia Consortium. Mapping genetic diversity with the GenomeIndia project. Nat Genet. 2025;57(4):767–773. doi:10.1038/s41588-025-02153-x (Data portal via IBDC: https://ibdc.dbt.gov.in/genomeindia/loadindex)

20. Wahlund S. Zusammensetzung von Populationen und Korrelationserscheinungen vom Standpunkt der Vererbungslehre aus betrachtet. Hereditas. 1928;11(1):65–106. doi:10.1111/j.1601-5223.1928.tb02483.x

21. Byrska-Bishop M, Evani US, Zhao X, et al. High-coverage whole-genome sequencing of the expanded 1000 Genomes Project cohort including 602 trios. Cell. 2022;185(18):3426–3440.e19. doi:10.1016/j.cell.2022.08.004

22. Schneider VA, Graves-Lindsay T, Howe K, et al. Evaluation of GRCh38 and de novo haploid genome assemblies demonstrates the enduring quality of the reference assembly. Genome Res. 2017;27(5):849–864. doi:10.1101/gr.213611.116

23. R Core Team. R: A Language and Environment for Statistical Computing. Vienna: R Foundation for Statistical Computing; 2024. Available at: https://www.R-project.org/

24. Cerezo M, Sollis E, Ji Y, et al. The NHGRI-EBI GWAS Catalog: standards for reusability, sustainability and diversity. Nucleic Acids Res. 2025;53(D1):D998–D1005. doi:10.1093/nar/gkae1070

25. Bycroft C, Freeman C, Petkova D, et al. The UK Biobank resource with deep phenotyping and genomic data. Nature. 2018;562(7726):203–209. doi:10.1038/s41586-018-0579-z

26. Sun BB, Chiou J, Traylor M, et al. Plasma proteomic associations with genetics and health in the UK Biobank (UKB-PPP). Nature. 2023;622(7982):329–338. doi:10.1038/s41586-023-06592-6

27. Kurki MI, Karjalainen J, Palta P, et al. FinnGen provides genetic insights from a well-phenotyped isolated population. Nature. 2023;613(7944):508–518. doi:10.1038/s41586-022-05473-8

28. Aragam KG, Jiang T, Goel A, et al. Discovery and systematic characterization of risk variants and genes for coronary artery disease in over a million participants. Nat Genet. 2022;54(12):1803– 1815. doi:10.1038/s41588-022-01233-6 (GCST90132314)

29. Mishra A, Malik R, Hachiya T, et al. Stroke genetics informs drug discovery and risk prediction across ancestries. Nature. 2022;611(7934):115–123. doi:10.1038/s41586-022-05165-3 (GCST90104540)

30. Ghodsian N, Abner E, Emdin CA, et al. Electronic health record-based genome-wide meta-analysis provides insights on the genetic architecture of non-alcoholic fatty liver disease. Cell Rep Med. 2021;2(11):100437. doi:10.1016/j.xcrm.2021.100437

31. Anstee QM, Darlay R, Cockell S, et al. Genome-wide association study of non-alcoholic fatty liver disease and steatohepatitis in a histologically characterised cohort. J Hepatol. 2020;73(3):505–515. doi:10.1016/j.jhep.2020.04.003.

32. Wuttke M, Li Y, Li M, et al. A catalog of genetic loci associated with kidney function from analyses of a million individuals. Nat Genet. 2019;51(6):957–972. doi:10.1038/s41588-019-0407-x.

33. Karczewski KJ, Gupta R, Kanai M, et al. Pan-UK Biobank GWAS improves discovery, analysis of genetic architecture, and resolution into ancestry-enriched effects. medRxiv. 2024. doi:10.1101/2024.03.13.24303864 (Downloads: https://pan.ukbb.broadinstitute.org/)

34. Giambartolomei C, Vukcevic D, Schadt EE, et al. Bayesian test for colocalisation between pairs of genetic association studies using summary statistics (coloc). PLoS Genet. 2014;10(5):e1004383. doi:10.1371/journal.pgen.1004383

35. Wallace C. A more accurate method for colocalisation analysis allowing for multiple causal variants. PLoS Genet. 2021;17(9):e1009440. doi:10.1371/journal.pgen.1009440

36. Lin Z, Pan W. A robust cis-Mendelian randomization method with application to drug target discovery. Nat Commun. 2024;15:6072. doi:10.1038/s41467-024-50385-y

37. Karczewski KJ, Francioli LC, Tiao G, et al. The mutational constraint spectrum quantified from variation in 141,456 humans (gnomAD and LOFTEE). Nature. 2020;581(7809):434–443. doi:10.1038/s41586-020-2308-7

38. Chen S, Francioli LC, Goodrich JK, et al. A genomic mutational constraint map using variation in 76,156 human genomes (gnomAD v4). Nature. 2024;625(7993):92–100. doi:10.1038/s41586-023-06045-0

39. Python Software Foundation. Python Language Reference, Version 3.x (with pandas, numpy, scipy, and matplotlib). Available at: https://www.python.org/

40. Bhatia G, Patterson N, Sankararaman S, Price AL. Estimating and interpreting FST: the impact of rare variants. Genome Res. 2013;23(9):1514–1521. doi:10.1101/gr.154831.113

41. McLaren W, Gil L, Hunt SE, et al. The Ensembl Variant Effect Predictor. Genome Biol. 2016;17(1):122. doi:10.1186/s13059-016-0974-4

42. Indian Council of Medical Research (ICMR). National Ethical Guidelines for Biomedical and Health Research Involving Human Participants. New Delhi: ICMR; 2017.

43. Schmidt AF, Finan C, Gordillo-Marañón M, et al. Genetic drug target validation using Mendelian randomisation. Nat Commun. 2020;11(1):3255. doi:10.1038/s41467-020-16969-0

44. Burgess S, Dudbridge F, Thompson SG. Combining information on multiple instrumental variables in Mendelian randomization: comparison of allele score and summarized data methods. Stat Med. 2015;34(11):1888–1903. doi:10.1002/sim.6835

