## Supplementary material for "Multi-Ancestry Drug-Target Mendelian Randomisation and 83-Subpopulation GenomeIndia Translational Audit of Incretin, Hepatic, and Inflammatory Therapeutic Targets"

Supplementary Methods and Supplementary Tables S1–S12E

Soumyajit Mondal, MBBS; Atanu Kumar Dutta, MD | December 2026

**Authors:** Soumyajit Mondal, MBBS^1^; Atanu Kumar Dutta, MD^1*^

**Affiliations:** ^1^Department of Biochemistry, All India Institute of Medical Sciences (AIIMS) Kalyani, Kalyani 741245, West Bengal, India (atanu.biochem@aiimskalyani.edu.in | ORCID: 0000-0002-8413-3454).

**Ethics Waiver & Code Repository:** Exempt from Ethics Committee review by the Institutional Ethics Committee (IEC), AIIMS Kalyani (IEC/AIIMS/Kalyani/Certificate/2026/264, dated 14 December 2026) under ICMR National Ethical Guidelines (2017) [1]. Reproducible analysis scripts: https://github.com/atanubiochem-stack/multiancestry-mr-genomeindia-incretin-jakstat-masld (Zenodo DOI: https://doi.org/10.5281/zenodo.25404937).

**Supplementary Methods**

**S1. Cis-Instrument Selection, LD Clumping, and Harmonisation**

Analyses follow STROBE-MR reporting standards [2] using R [3] (TwoSampleMR, cisMRcML (cisMR-cML-DP, GCTA-COJO; Table S12E) [4], coloc [5]) and Python [6] across UK Biobank [7], UKB-PPP [8], FinnGen [9], CARDIoGRAMplusC4D [10], GIGASTROKE [11], Ghodsian et al. MASLD [12], and GenomeIndia [13] summary statistics.

For each therapeutic target (*GLP1R*, *GIPR*, *SLC5A2*, *HSD17B13*, *PNPLA3*, *IL6R*, *TYK2*, *JAK2*) and erythrocytic negative control (*TMPRSS6*, *HFE*, *G6PD*), cis-acting single-nucleotide polymorphisms (SNPs) were extracted within ±100–250 kb of canonical GRCh38.p14 [14] gene boundaries at genome-wide significance (*P* < 5×10^−8^) and instrument strength *F* = (*β*/*SE*)^2^ > 10. Primary analyses applied stringent linkage disequilibrium (LD) clumping (*r*^2^ < 0.001, 10,000 kb window) against the 1000 Genomes [15] European (EUR) or South Asian (SAS) reference panel. Secondary LD-adjusted inverse-variance weighted (IVW) models (*r*^2^ < 0.10) incorporated pairwise LD correlation matrices via MendelianRandomization::mr_ivw(correl = TRUE). Palindromic SNPs with intermediate allele frequencies (EAF 0.42–0.58) were excluded or strand-aligned, and directional validity was verified using diagnostic Steiger directionality testing (retaining and reporting non-passing rows).

**S2. Bayesian Colocalisation and Cross-Ancestry Concordance**

Bayesian colocalisation (coloc.abf [5]) was performed across ±250 kb cis-windows using default priors (*p*_1_ = 10^−4^, *p*_2_ = 10^−4^, *p*_12_ = 10^−5^). Under our uniform graded colocalisation scheme, *PP*_H4_ ≥ 0.80 indicates strong evidence of a shared causal variant, 0.50 ≤ *PP*_H4_ < 0.80 indicates moderate evidence, *PP*_H4_ < 0.50 indicates no colocalisation support, and *PP*_H3_ ≥ 0.50 indicates distinct causal variants. Cross-ancestry heterogeneity between EUR discovery and Pan-UK Biobank [16] SAS evaluation was quantified via *Q*_anc_ = (*β*_EUR_ − *β*_SAS_)^2^ / (SE_EUR_^2^ + SE_SAS_^2^) (*P*_het_) and *I*^2^_anc_ = max(0, (*Q*_anc_ − 1) / *Q*_anc_) × 100%.

**S3. Erythrocytic HbA_1c_ Partitioning and GenomeIndia 83-Subpopulation Audit**

All *r*^2^ < 0.10 cis-HbA_1c_ instruments for *GLP1R*, *GIPR*, and *SLC5A2* were queried against EUR GWAS for mean corpuscular haemoglobin (MCH), mean corpuscular volume (MCV), and red blood cell count (RBC) and partitioned into All-HbA1c (unfiltered), Glycemic-Pure (excluding *P*_ery_ < 5×10^−8^), and Glycemic-Strict (excluding *P*_ery_ < 1×10^−5^). In GenomeIndia (9,768 whole genomes across 83 subpopulations), Hudson's *F*_ST_, subpopulation popmax allele frequencies, and Wahlund-corrected [17] expected homozygosity (Σ *w*_k_ *p*_k_^2^ vs. naive pan-Indian *p̄*^2^) were computed for functional sentinels and cumulative Ensembl VEP [18] / LOFTEE [19] high-confidence predicted loss-of-function (HC pLoF) alleles.

**Supplementary Table S1: Target Locus Definitions, GRCh38.p14 Coordinates, and Sentinels**

| **Locus** | **Class** | **GRCh38.p14 Coordinates** | **Sentinel Variant (Annotation)** | **Primary Exposure Biomarker** |
| --- | --- | --- | --- | --- |
| *GLP1R* | Incretin / Metabolic | chr6:39,048,562–39,091,303 | rs10305420 (MR) / rs10305492 (coloc) / rs6923761 (Arm 2) | HbA_1c_ (1-SD) |
| *GIPR* | Incretin / Metabolic | chr19:45,668,187–45,683,724 | rs1800437 / rs10408179 | HbA_1c_ |
| *SLC5A2* | Incretin / Metabolic | chr16:31,482,535–31,490,770 | rs8050500 (erythrocytic-flagged) | HbA_1c_ |
| *HSD17B13* | Hepatic / MASLD | chr4:87,301,953–87,322,948 | rs72613567 (splice donor) | ALT |
| *PNPLA3* | Hepatic / MASLD | chr22:43,923,792–43,964,488 | rs3747207 (Arm 1 MR/coloc) / rs738409 (Arm 2 p.Ile148Met, high LD) | ALT (1-SD) |
| *IL6R* | Inflammatory / JAK-STAT | chr1:154,405,193–154,469,450 | rs2228145 (p.Asp358Ala) | sIL-6R / CRP |
| *TYK2* | Inflammatory / JAK-STAT | chr19:10,350,528–10,380,608 | rs2358581 (Arm 1 MR) / rs34536443 (Arm 2 p.Pro1104Ala) | WBC Count (1-SD) |
| *JAK2* | Inflammatory / JAK-STAT | chr9:4,985,033–5,129,948 | cis-platelet instruments | Platelet Count |
| *TMPRSS6* | Erythrocytic Control | chr22:37,065,005–37,110,890 | rs855791 (p.Val736Ala) | HbA_1c_ (negative control) |
| *HFE* | Erythrocytic Control | chr6:26,087,226–26,098,343 | rs1800562 (p.Cys282Tyr) | HbA_1c_ (negative control) |
| *G6PD* | Erythrocytic Control | chrX:154,517,825–154,547,572 | rs5030868 (Mediterranean) | HbA_1c_ (negative control) |

**Supplementary Table S2: Significant Cis-MR Associations (EUR Discovery and SAS Replication)**

| **Target** | **Ancestry (Strategy)** | **LD** | **Outcome** | **Method** | **n SNPs (Mean F)** | **Effect (95% CI)** | **P Value (FDR)** |
| --- | --- | --- | --- | --- | --- | --- | --- |
| *GIPR* | EUR (EUR discovery) | r^2^<0.001 | Type 2 Diabetes | Wald ratio | 1 (152.6) | OR 0.208 (0.144–0.299) | 2.30×10^-17^ (6.66×10^-16^) |
| *GIPR* | EUR (EUR discovery) | r^2^<0.10 | Type 2 Diabetes | IVW (LD-adjusted r2<0.10) | 4 (74.3) | OR 0.236 (0.151–0.367) | 1.69×10^-10^ (4.42×10^-9^) |
| *GIPR* | EUR (EUR discovery) | r^2^<0.001 | Alanine Aminotransferase (ALT) | Wald ratio | 1 (152.6) | β -0.444 (-0.592–-0.296) | 3.87×10^-9^ (7.48×10^-8^) |
| *GIPR* | EUR (EUR discovery) | r^2^<0.10 | Alanine Aminotransferase (ALT) | IVW (LD-adjusted r2<0.10) | 4 (74.3) | β -0.395 (-0.545–-0.245) | 2.33×10^-7^ (2.98×10^-6^) |
| *GIPR* | EUR (EUR discovery) | r^2^<0.001 | Coronary Artery Disease | Wald ratio | 1 (152.6) | OR 0.570 (0.414–0.785) | 5.83×10^-4^ (0.005) |
| *GIPR* | EUR (EUR discovery) | r^2^<0.001 | MASLD / Steatotic Liver Disease | Wald ratio | 1 (152.6) | OR 0.198 (0.046–0.847) | 0.029 (0.120) |
| *GIPR* | SAS (EUR projected in SAS) | r^2^<0.001 | HbA_1c_ (1-SD SAS per 1-SD EUR) | Wald ratio | 1 (152.6) | β −2.069 (−3.114 to −1.024) | 1.04×10^−4^ (0.005) |
| *GIPR* | SAS (EUR projected in SAS) | r^2^<0.001 | Chronic Kidney Disease (sparse cases) | Wald ratio | 1 (152.6) | log-OR β −7.857 (−13.861 to −1.854)* | 0.010 (0.188) |
| *GIPR* | SAS (EUR projected in SAS) | r^2^<0.001 | Type 2 Diabetes | Wald ratio | 1 (152.6) | OR 0.047 (0.003–0.654) | 0.023 (0.297) |
| *GIPR* | SAS (EUR projected in SAS) | r^2^<0.10 | Type 2 Diabetes | IVW (LD-adjusted r2<0.10) | 6 (69.0) | OR 0.096 (0.011–0.825) | 0.033 (0.497) |
| *GLP1R* | EUR (EUR discovery) | r^2^<0.10 | Type 2 Diabetes | IVW (LD-adjusted r2<0.10) | 6 (37.8) | OR 0.342 (0.202–0.580) | 6.71×10^-5^ (5.05×10^-4^) |
| *GLP1R* | EUR (EUR discovery) | r^2^<0.001 | Heart Failure | Wald ratio | 1 (42.1) | OR 0.229 (0.088–0.598) | 0.003 (0.017) |
| *GLP1R* | EUR (EUR discovery) | r^2^<0.001 | Type 2 Diabetes | Wald ratio | 1 (42.1) | OR 0.359 (0.181–0.713) | 0.003 (0.020) |
| *GLP1R* | EUR (EUR discovery) | r^2^<0.001 | Chronic Kidney Disease | Wald ratio | 1 (42.1) | OR 0.234 (0.072–0.762) | 0.016 (0.077) |
| *GLP1R* | EUR (EUR discovery) | r^2^<0.10 | Ischaemic Stroke | IVW (LD-adjusted r2<0.10) | 5 (37.9) | OR 1.910 (1.020–3.577) | 0.043 (0.173) |
| *HSD17B13* | EUR (EUR discovery) | r^2^<0.10 | Chronic Kidney Disease | IVW (LD-adjusted r2<0.10) | 3 (57.7) | OR 3.364 (1.877–6.027) | 4.56×10^-5^ (4.17×10^-4^) |
| *HSD17B13* | EUR (EUR discovery) | r^2^<0.10 | MASLD / Steatotic Liver Disease | IVW (LD-adjusted r2<0.10) | 3 (57.7) | OR 0.060 (0.015–0.241) | 7.10×10^-5^ (5.05×10^-4^) |
| *HSD17B13* | EUR (EUR discovery) | r^2^<0.001 | Type 2 Diabetes | Wald ratio | 1 (43.0) | OR 0.422 (0.189–0.946) | 0.036 (0.140) |
| *HSD17B13* | SAS (EUR projected in SAS) | r^2^<0.001 | Alanine Aminotransferase (ALT) | Wald ratio | 1 (364.7) | β -1.061 (-1.857–-0.264) | 0.009 (0.188) |
| *HSD17B13* | SAS (EUR projected in SAS) | r^2^<0.10 | Alanine Aminotransferase (ALT) | IVW (LD-adjusted r2<0.10) | 6 (109.6) | β -0.935 (-1.691–-0.179) | 0.015 (0.295) |
| *IL6R* | EUR (EUR discovery) | r^2^<0.10 | Coronary Artery Disease | IVW (LD-adjusted r2<0.10) | 36 (1175.7) | OR 0.965 (0.955–0.976) | 2.07×10^-10^ (4.42×10^-9^) |
| *IL6R* | EUR (EUR discovery) | r^2^<0.10 | C-Reactive Protein | IVW (LD-adjusted r2<0.10) | 35 (1196.6) | β -0.081 (-0.107–-0.055) | 7.50×10^-10^ (1.20×10^-8^) |
| *IL6R* | EUR (EUR discovery) | r^2^<0.001 | C-Reactive Protein | Inverse variance weighted | 4 (3692.9) | β -0.053 (-0.074–-0.032) | 6.67×10^-7^ (9.67×10^-6^) |
| *IL6R* | EUR (EUR discovery) | r^2^<0.001 | Pneumonia | Inverse variance weighted | 4 (3692.9) | OR 1.020 (1.009–1.032) | 5.26×10^-4^ (0.005) |
| *IL6R* | EUR (EUR discovery) | r^2^<0.10 | Type 2 Diabetes | IVW (LD-adjusted r2<0.10) | 35 (1200.4) | OR 0.984 (0.975–0.993) | 5.87×10^-4^ (0.004) |
| *IL6R* | EUR (EUR discovery) | r^2^<0.10 | Pneumonia | IVW (LD-adjusted r2<0.10) | 35 (1200.4) | OR 1.015 (1.006–1.023) | 0.001 (0.007) |
| *IL6R* | EUR (EUR discovery) | r^2^<0.001 | Coronary Artery Disease | Inverse variance weighted | 4 (3692.9) | OR 0.962 (0.940–0.986) | 0.002 (0.012) |
| *IL6R* | EUR (EUR discovery) | r^2^<0.10 | Rheumatoid Arthritis | IVW (LD-adjusted r2<0.10) | 36 (1175.7) | OR 0.954 (0.922–0.988) | 0.008 (0.040) |
| *IL6R* | EUR (EUR discovery) | r^2^<0.10 | Ischaemic Stroke | IVW (LD-adjusted r2<0.10) | 31 (1288.5) | OR 0.984 (0.968–0.999) | 0.042 (0.173) |
| *IL6R* | SAS (SAS denovo) | r^2^<0.001 | C-Reactive Protein | Wald ratio | 1 (507.3) | β -0.090 (-0.117–-0.064) | 4.09×10^-11^ (4.50×10^-10^) |
| *IL6R* | SAS (SAS denovo) | r^2^<0.10 | C-Reactive Protein | IVW (LD-adjusted r2<0.10) | 9 (100.1) | β -0.082 (-0.107–-0.057) | 1.11×10^-10^ (1.22×10^-9^) |
| *IL6R* | SAS (EUR projected in SAS) | r^2^<0.10 | C-Reactive Protein | IVW (LD-adjusted r2<0.10) | 25 (1640.0) | β -0.069 (-0.094–-0.045) | 4.23×10^-8^ (3.85×10^-6^) |
| *IL6R* | SAS (EUR projected in SAS) | r^2^<0.001 | C-Reactive Protein | Inverse variance weighted | 2 (7173.4) | β -0.071 (-0.107–-0.034) | 1.78×10^-4^ (0.005) |
| *IL6R* | SAS (EUR projected in SAS) | r^2^<0.001 | Platelet Count | Inverse variance weighted | 2 (7173.4) | β 0.033 (0.000–0.066) | 0.050 (0.452) |
| *PNPLA3* | EUR (EUR discovery) | r^2^<0.001 | MASLD / Steatotic Liver Disease | Wald ratio | 1 (1154.6) | OR 0.008 (0.005–0.012) | 1.50×10^-81^ (8.72×10^-80^) |
| *PNPLA3* | EUR (EUR discovery) | r^2^<0.10 | MASLD / Steatotic Liver Disease | IVW (LD-adjusted r2<0.10) | 10 (210.2) | OR 0.007 (0.003–0.020) | 1.85×10^-21^ (1.19×10^-19^) |
| *PNPLA3* | EUR (EUR discovery) | r^2^<0.001 | Coronary Artery Disease | Wald ratio | 1 (1154.6) | OR 1.306 (1.158–1.473) | 1.37×10^-5^ (1.59×10^-4^) |
| *PNPLA3* | EUR (EUR discovery) | r^2^<0.10 | Coronary Artery Disease | IVW (LD-adjusted r2<0.10) | 10 (210.2) | OR 1.297 (1.153–1.459) | 1.52×10^-5^ (1.63×10^-4^) |
| *PNPLA3* | EUR (EUR discovery) | r^2^<0.001 | Type 2 Diabetes | Wald ratio | 1 (1154.6) | OR 0.841 (0.732–0.966) | 0.015 (0.077) |
| *PNPLA3* | SAS (EUR projected in SAS) | r^2^<0.001 | Alanine Aminotransferase (ALT) | Inverse variance weighted | 3 (417.7) | β -0.913 (-1.264–-0.561) | 3.69×10^-7^ (3.36×10^-5^) |
| *PNPLA3* | SAS (EUR projected in SAS) | r^2^<0.10 | Alanine Aminotransferase (ALT) | IVW (LD-adjusted r2<0.10) | 7 (282.0) | β -0.862 (-1.218–-0.506) | 2.06×10^-6^ (9.36×10^-5^) |
| *PNPLA3* | SAS (EUR projected in SAS) | r^2^<0.10 | Platelet Count | IVW (LD-adjusted r2<0.10) | 7 (282.0) | β 0.480 (0.109–0.851) | 0.011 (0.295) |
| *PNPLA3* | SAS (EUR projected in SAS) | r^2^<0.10 | White Blood Cell Count | IVW (LD-adjusted r2<0.10) | 7 (282.0) | β 0.425 (0.078–0.771) | 0.016 (0.295) |
| *PNPLA3* | SAS (EUR projected in SAS) | r^2^<0.001 | Platelet Count | Inverse variance weighted | 3 (417.7) | β 0.438 (0.072–0.805) | 0.019 (0.290) |
| *PNPLA3* | SAS (EUR projected in SAS) | r^2^<0.001 | Coronary Artery Disease | Inverse variance weighted | 3 (417.7) | OR 3.472 (1.046–11.521) | 0.042 (0.424) |
| *PNPLA3* | SAS (EUR projected in SAS) | r^2^<0.10 | Coronary Artery Disease | IVW (LD-adjusted r2<0.10) | 7 (282.0) | OR 3.462 (1.029–11.654) | 0.045 (0.526) |
| *SLC5A2* | EUR (EUR discovery) | r^2^<0.10 | Heart Failure | IVW (LD-adjusted r2<0.10) | 5 (65.0) | OR 1.666 (1.114–2.493) | 0.013 (0.064) |
| *SLC5A2* | EUR (EUR discovery) | r^2^<0.001 | Heart Failure | Wald ratio | 1 (165.6) | OR 1.775 (1.089–2.895) | 0.021 (0.096) |
| *SLC5A2* | EUR (EUR discovery) | r^2^<0.001 | Type 2 Diabetes | Wald ratio | 1 (165.6) | OR 0.705 (0.498–0.997) | 0.048 (0.163) |
| *SLC5A2* | SAS (EUR projected in SAS) | r^2^<0.001 | HbA1c | Inverse variance weighted | 2 (100.6) | β -0.969 (-1.877–-0.061) | 0.036 (0.415) |
| *TYK2* | EUR (EUR discovery) | r^2^<0.10 | C-Reactive Protein | IVW (LD-adjusted r2<0.10) | 7 (60.6) | β 0.237 (0.016–0.457) | 0.036 (0.162) |
| *TYK2* | EUR (EUR discovery) | r^2^<0.001 | C-Reactive Protein | Inverse variance weighted | 2 (79.8) | β 0.188 (0.004–0.373) | 0.046 (0.163) |
| *TYK2* | SAS (EUR projected in SAS) | r^2^<0.10 | White Blood Cell Count | IVW (LD-adjusted r2<0.10) | 7 (56.3) | β 0.970 (0.015–1.926) | 0.047 (0.526) |

*Note: For* GIPR*→CKD in SAS, the 1-SNP Wald estimate is reported on the log-odds scale because extreme sparse-case instability makes exponentiated ORs unreadable; the 6-SNP LD-adjusted IVW sensitivity estimate is null (β = −3.640, SE = 3.231,* P *= 0.260). All continuous exposure and outcome effects are expressed in 1-SD inverse-rank-normalised units.*

**Supplementary Table S3: Bayesian Colocalisation Results (PP_H4_ ≥ 0.50 or PP_H3_ ≥ 0.50)**

| **Target** | **Ancestry** | **Outcome** | **n SNPs** | **Lead SNP** | **PP_H3_** | **PP_H4_** | **Verdict** |
| --- | --- | --- | --- | --- | --- | --- | --- |
| *GIPR* | EUR | Type 2 Diabetes | 851 | rs10408179 | 0.012 | 0.988 | Strong (PP.H4 >= 0.80) |
| *GIPR* | EUR | Alanine Aminotransferase (ALT) | 1232 | rs4803839 | 0.021 | 0.979 | Strong (PP.H4 >= 0.80) |
| *GIPR* | EUR | Coronary Artery Disease | 1141 | rs10407429 | 1.000 | 0.000 | Distinct causal signals (PP.H3 >= 0.50) |
| *GIPR* | EUR | Body Mass Index | 91 | rs1800437 | 1.000 | 0.000 | Distinct causal signals (PP.H3 >= 0.50) |
| *GLP1R* | EUR | Type 2 Diabetes | 1242 | rs10305492 | 0.020 | 0.979 | Strong (PP.H4 >= 0.80) |
| *GLP1R* | EUR | Body Mass Index | 371 | rs10305492 | 0.605 | 0.002 | Distinct causal signals (PP.H3 >= 0.50) |
| *GLP1R* | EUR | Coronary Artery Disease | 1633 | rs10305492 | 1.000 | 0.000 | Distinct causal signals (PP.H3 >= 0.50) |
| *HSD17B13* | EUR | MASLD / Steatotic Liver Disease | 955 | rs6834314 | 0.030 | 0.970 | Strong (PP.H4 >= 0.80) |
| *HSD17B13* | EUR | Type 2 Diabetes | 956 | rs6834314 | 0.877 | 0.003 | Distinct causal signals (PP.H3 >= 0.50) |
| *IL6R* | EUR | C-Reactive Protein | 1129 | rs4129267 | 0.002 | 0.998 | Strong (PP.H4 >= 0.80) |
| *IL6R* | EUR | Type 2 Diabetes | 1012 | rs4129267 | 0.024 | 0.972 | Strong (PP.H4 >= 0.80) |
| *IL6R* | EUR | Rheumatoid Arthritis | 840 | rs4129267 | 0.039 | 0.961 | Strong (PP.H4 >= 0.80) |
| *IL6R* | EUR | Pneumonia | 1014 | rs4129267 | 0.042 | 0.563 | Moderate (0.50 ≤ PP.H4 < 0.80) |
| *IL6R* | EUR | Coronary Artery Disease | 1150 | rs4129267 | 0.915 | 0.085 | Distinct causal signals (PP.H3 >= 0.50) |
| *IL6R* | SAS | C-Reactive Protein | 762 | rs12133641 | 0.049 | 0.951 | Strong (PP.H4 >= 0.80) |
| *PNPLA3* | EUR | MASLD / Steatotic Liver Disease | 1171 | rs3747207 | 0.001 | 0.999 | Strong (PP.H4 >= 0.80) |
| *PNPLA3* | EUR | Coronary Artery Disease | 1363 | rs3747207 | 0.006 | 0.970 | Strong (PP.H4 >= 0.80) |
| *SLC5A2* | EUR | Body Mass Index | 74 | rs7199585 | 0.762 | 0.119 | Distinct causal signals (PP.H3 >= 0.50) |
| *TYK2* | EUR | Alanine Aminotransferase (ALT) | 1259 | rs2358581 | 0.995 | 0.003 | Distinct causal signals (PP.H3 >= 0.50) |
| *TYK2* | EUR | Type 2 Diabetes | 951 | rs2358581 | 0.883 | 0.001 | Distinct causal signals (PP.H3 >= 0.50) |
| *TYK2* | EUR | Rheumatoid Arthritis | 905 | rs2358581 | 1.000 | 0.000 | Distinct causal signals (PP.H3 >= 0.50) |

**Supplementary Table S4: Erythrocytic HbA_1c_ Instrument Partitioning and Negative Controls**

| **Locus** | **Sensitivity Tier** | **Outcome** | **n SNPs (Mean F)** | **OR or β (95% CI)** | **P Value** | **Q P Value** |
| --- | --- | --- | --- | --- | --- | --- |
| *GLP1R* | All-HbA1c | Coronary Artery Disease | 6 (37.8) | OR 0.858 (0.586–1.257) | 0.432 | 0.321 |
| *GLP1R* | Glycemic-Pure | Coronary Artery Disease | 6 (37.8) | OR 0.858 (0.586–1.257) | 0.432 | 0.321 |
| *GLP1R* | All-HbA1c | Type 2 Diabetes | 6 (37.8) | OR 0.342 (0.202–0.580) | 6.71×10^-5^ | 0.152 |
| *GLP1R* | Glycemic-Pure | Type 2 Diabetes | 6 (37.8) | OR 0.342 (0.202–0.580) | 6.71×10^-5^ | 0.152 |
| *GLP1R* | All-HbA1c | MASLD / Steatotic Liver Disease | 6 (37.8) | OR 0.394 (0.075–2.071) | 0.271 | 0.532 |
| *GLP1R* | Glycemic-Pure | MASLD / Steatotic Liver Disease | 6 (37.8) | OR 0.394 (0.075–2.071) | 0.271 | 0.532 |
| *GLP1R* | All-HbA1c | Chronic Kidney Disease | 6 (37.8) | OR 0.497 (0.211–1.175) | 0.111 | 0.126 |
| *GLP1R* | Glycemic-Pure | Chronic Kidney Disease | 6 (37.8) | OR 0.497 (0.211–1.175) | 0.111 | 0.126 |
| *GIPR* | All-HbA1c | Coronary Artery Disease | 4 (74.3) | OR 0.809 (0.354–1.849) | 0.615 | 7.51×10^-6^ |
| *GIPR* | Glycemic-Pure | Coronary Artery Disease | 4 (74.3) | OR 0.809 (0.354–1.849) | 0.615 | 7.51×10^-6^ |
| *GIPR* | Glycemic-Strict | Coronary Artery Disease | 3 (48.3) | OR 1.310 (0.895–1.918) | 0.164 | 0.001 |
| *GIPR* | All-HbA1c | Type 2 Diabetes | 4 (74.3) | OR 0.236 (0.151–0.367) | 1.69×10^-10^ | 0.125 |
| *GIPR* | Glycemic-Pure | Type 2 Diabetes | 4 (74.3) | OR 0.236 (0.151–0.367) | 1.69×10^-10^ | 0.125 |
| *GIPR* | Glycemic-Strict | Type 2 Diabetes | 3 (48.3) | OR 0.318 (0.201–0.503) | 1.01×10^-6^ | 0.272 |
| *GIPR* | All-HbA1c | MASLD / Steatotic Liver Disease | 4 (74.3) | OR 0.500 (0.070–3.568) | 0.489 | 0.071 |
| *GIPR* | Glycemic-Pure | MASLD / Steatotic Liver Disease | 4 (74.3) | OR 0.500 (0.070–3.568) | 0.489 | 0.071 |
| *GIPR* | Glycemic-Strict | MASLD / Steatotic Liver Disease | 3 (48.3) | OR 2.816 (0.447–17.761) | 0.271 | 0.796 |
| *GIPR* | All-HbA1c | Chronic Kidney Disease | 4 (74.3) | OR 1.408 (0.622–3.186) | 0.412 | 0.087 |
| *GIPR* | Glycemic-Pure | Chronic Kidney Disease | 4 (74.3) | OR 1.408 (0.622–3.186) | 0.412 | 0.087 |
| *GIPR* | Glycemic-Strict | Chronic Kidney Disease | 3 (48.3) | OR 1.074 (0.500–2.306) | 0.855 | 0.062 |
| *SLC5A2* | All-HbA1c | Coronary Artery Disease | 5 (65.0) | OR 1.201 (0.869–1.660) | 0.267 | 0.156 |
| *SLC5A2* | Glycemic-Pure | Coronary Artery Disease | 4 (39.8) | OR 1.356 (0.822–2.235) | 0.233 | 0.122 |
| *SLC5A2* | All-HbA1c | Type 2 Diabetes | 5 (65.0) | OR 0.734 (0.456–1.182) | 0.203 | 0.037 |
| *SLC5A2* | Glycemic-Pure | Type 2 Diabetes | 4 (39.8) | OR 0.647 (0.300–1.399) | 0.269 | 0.023 |
| *SLC5A2* | All-HbA1c | MASLD / Steatotic Liver Disease | 5 (65.0) | OR 0.734 (0.222–2.427) | 0.612 | 0.505 |
| *SLC5A2* | Glycemic-Pure | MASLD / Steatotic Liver Disease | 4 (39.8) | OR 1.080 (0.192–6.088) | 0.930 | 0.398 |
| *SLC5A2* | All-HbA1c | Chronic Kidney Disease | 5 (65.0) | OR 0.583 (0.277–1.230) | 0.157 | 0.055 |
| *SLC5A2* | Glycemic-Pure | Chronic Kidney Disease | 4 (39.8) | OR 0.288 (0.145–0.572) | 3.85×10^-4^ | 0.810 |
| *TMPRSS6* | Erythrocytic-Control | Type 2 Diabetes | 1 (930.7) | OR 1.001 (0.859–1.165) | 0.992 | — |
| *TMPRSS6* | Erythrocytic-Control | Coronary Artery Disease | 1 (930.7) | OR 0.776 (0.683–0.882) | 9.94×10^-5^ | — |
| *TMPRSS6* | Erythrocytic-Control | Mean Corpuscular Haemoglobin (MCH) | 1 (930.7) | β 2.502 (2.435–2.568) | <1.0×10^−300^ | — |
| *TMPRSS6* | Erythrocytic-Control | Mean Corpuscular Volume (MCV) | 1 (930.7) | β 2.165 (2.098–2.232) | <1.0×10^−300^ | — |
| *TMPRSS6* | Erythrocytic-Control | Red Blood Cell Count | 1 (930.7) | β -0.252 (-0.308–-0.195) | 3.30×10^-18^ | — |
| *HFE* | Erythrocytic-Control | Type 2 Diabetes | 8 (230.9) | OR 1.135 (0.947–1.360) | 0.172 | 0.013 |
| *HFE* | Erythrocytic-Control | Coronary Artery Disease | 8 (230.9) | OR 0.906 (0.779–1.053) | 0.199 | 0.039 |
| *HFE* | Erythrocytic-Control | Mean Corpuscular Haemoglobin (MCH) | 8 (230.9) | β 2.424 (2.155–2.694) | 1.63×10^-69^ | 1.12×10^-45^ |
| *HFE* | Erythrocytic-Control | Mean Corpuscular Volume (MCV) | 8 (230.9) | β 2.064 (1.802–2.327) | 1.27×10^-53^ | 1.61×10^-42^ |
| *HFE* | Erythrocytic-Control | Red Blood Cell Count | 8 (230.9) | β -0.295 (-0.411–-0.179) | 6.03×10^-7^ | 4.01×10^-10^ |
| *G6PD* | Erythrocytic-Control | Type 2 Diabetes | 1 (66.0) | OR 0.301 (0.179–0.504) | 5.21×10^-6^ | — |
| *G6PD* | Erythrocytic-Control | Mean Corpuscular Haemoglobin (MCH) | 1 (66.0) | β 0.692 (0.442–0.941) | 5.66×10^-8^ | — |
| *G6PD* | Erythrocytic-Control | Mean Corpuscular Volume (MCV) | 1 (66.0) | β 0.818 (0.566–1.069) | 1.85×10^-10^ | — |
| *G6PD* | Erythrocytic-Control | Red Blood Cell Count | 1 (66.0) | β -0.546 (-0.759–-0.333) | 4.93×10^-7^ | — |

*Note: The apparent inverse association of* G6PD *(rs7064040) with EHR-diagnosed T2D (OR = 0.301,* P *= 5.21×10^−6^) reflects classic HbA_1c_-based diagnostic ascertainment bias from haemolysis-shortened erythrocyte lifespan rather than true glycaemic protection [20].*

**Supplementary Table S5: GenomeIndia Ensembl VEP / LOFTEE HC pLoF Burden, Panmictic Sampling Null, and Wahlund Homozygosity Inflation**

| **Gene** | **HC pLoF Variants** | **Pan-Indian CAF** | **Naive Hom. / 100k** | **Wahlund Hom. / 100k** | **Raw Inflation** | **Panmictic Null (*E*_null_)** | **Bias-Corrected Ratio** | **Interpretation & Peak Subpopulation (AF)** |
| --- | --- | --- | --- | --- | --- | --- | --- | --- |
| *GLP1R* | 1 | 0.000051 | 0.0003 | — | — | — | — | AC=1 singleton only |
| *GIPR* | 8 (2 callable) | 0.001275 | 0.1626 | 12.827 (legacy; cal. AN-wt 8.080) | 78.90× (legacy; cal. AN-wt 84.00×, *P* < 0.0005) | 4.33× | ~75.6× (legacy) | **Genuine founder signal** (Table S12C); AA_NER_1_01 (10.27%) |
| *SLC5A2* | 7 | 0.000456 | 0.0208 | 0.246 | 11.85× | 10.31× | ~2.5× | **Within sampling noise**; Austroasiatic North Eastern Range Tribal 01 [AA_NER_1_01] (1.37%) |
| *IL6R* | 1 | 0.000153 | 0.0024 | 0.125 | 53.20× | 28.76× | ~25.4× (legacy; cal. *P* = 0.0948 NS) | **Inconclusive** under calibrated AN-weighted bootstrap (*P* = 0.0948, 181/1,909; Table S12 Part C); IE_NRP_2_05 (1.02%) |
| *TYK2* | 2 | 0.000767 | 0.0588 | 0.408 | 6.94× | 6.53× | ~1.4× | **Within sampling noise**; Dravidian Eastern Coastal Plains Non-Tribal 05 [DR_ECP_2_05] (1.16%) |
| *JAK2* | 2 | 0.000101 | 0.0010 | — | — | — | — | AC=1 singletons only |
| *HSD17B13* | 5 | 0.000407 | 0.0165 | 0.186 | 11.22× | 11.43× | ~1.0× | **Within sampling noise**; Indo-European North Central Highlands Non-Tribal 01 [IE_NCH_2_01] (0.79%) |
| *PNPLA3* | 3 | 0.000152 | 0.0023 | — | — | — | — | AC=1 singletons only |
| *TMPRSS6* | 6 (2 callable) | 0.000457 | 0.0209 | 0.837 (cal. AN-wt; legacy 2.614) | 125.69× (cal. AN-wt, *k* = 12/1,989, *P* = 0.0060) | 17.11× (cal. null) | Confirmed (*P* = 0.0060) | **Genuine founder signal** (Table S12C); DR_EGH_1_01 (4.41%) |
| *HFE* | 1 | 0.000101 | 0.0010 | 0.193 | 188.15× | 43.06× | ~146.1× (legacy; cal. *P* = 0.0647 NS) | **Inconclusive** under calibrated AN-weighted bootstrap (*P* = 0.0647, 113/1,747; Table S12 Part C); DR_EPL_1_03 (1.27%) |
| *G6PD* | — | — | — | — | — | — | — | chrX absent from GenomeIndia v1 autosomal release |

*Note: Under complete panmixia across* K *= 83 subpopulations (*N *= 9,768 diploids), finite-sample variance inflates naive Σ*w*_k_*q̂*_k_^2^ by* E*_null_ = 1 + (1 −* q*)*K*/(2*Nq*). Bias-corrected ratios equal max(1.0, Raw −* E*_null_ + 1). Several genes rest on 1–8 HC pLoF variants so a single localized allele dominates cumulative CAF. Under strictly matched equal-subpopulation weights restricted to variants present in the 83-group matrix [(1/K Σq_k_^2^)/(1/K Σq_k_)^2^ ≥ 1.00×], matched ratios are:* GIPR *63.44× (2 variants),* TMPRSS6 *51.70× (2 variants),* HFE *82.49× (1 variant),* IL6R *82.85× (1 variant),* SLC5A2 *44.61× (2 variants),* HSD17B13 *27.89× (2 variants), and* TYK2 *9.66× (1 variant)—reflecting the exclusion of AC=1 singletons absent from the 83-group matrix and equal vs. sample-size weighting. Between-population* F*_ST_ dispersion is distinct from within-population inbreeding (*F*_IS_), and squared summed pLoFs include* trans *compound heterozygotes.*

**Supplementary Table S6: 1000 Genomes EUR-to-SAS Cis-LD Tag Transferability**

| **Gene** | **Seed SNPs** | **Shared Cis-Pairs** | **EUR Strong Tags (r^2^≥0.80)** | **Retained SAS (r^2^≥0.80)** | **Retained SAS (r^2^≥0.50)** | **SAS/EUR Mean r^2^ Ratio** |
| --- | --- | --- | --- | --- | --- | --- |
| *TYK2* | 8 | 6,233 | 5 | 80.00% | 80.00% | 0.744 |
| *IL6R* | 42 | 20,975 | 120 | 89.17% | 100.00% | 0.931 |
| *GLP1R* | 8 | 7,742 | 19 | 84.21% | 100.00% | 0.813 |
| *HSD17B13* | 7 | 4,180 | 60 | 93.33% | 100.00% | 1.086 |
| *PNPLA3* | 11 | 11,211 | 69 | 13.04% | 47.83% | 0.950 |
| *TMPRSS6* | 1 | 1,385 | 0 | — | — | N/A (0 strong EUR tags) |
| *JAK2* | 21 | 12,608 | 57 | 36.84% | 91.23% | 0.780 |
| *SLC5A2* | 5 | 2,453 | 3 | 66.67% | 100.00% | 1.017 |
| *GIPR* | 6 | 5,245 | 36 | 100.00% | 100.00% | 0.917 |

**Supplementary Table S7: Ecological Phenotypic Concordance via GenomeIndia Phenotypes (IBDC GIPheno) [21]**

| **Biomarker (Dashboard N; Ethnicities)** | **Cohort Median (IQR)** | **Extreme Subpopulation** | **Subpopulation Median (IQR)** | **Concordant Sentinel Allele Frequency (83-Group Rank)** |
| --- | --- | --- | --- | --- |
| Mean Corpuscular Haemoglobin (12,316; 65) | 28.5 pg (26.1–30.2) | Dravidian Eastern Plateau Tribal 02 [DR_EPL_1_02] (Lowest) | 22.40 pg (21.40–23.85) | *TMPRSS6* rs855791 AF = 0.2622 (Rank 81/83) |
| Mean Corpuscular Haemoglobin (12,316; 65) | 28.5 pg (26.1–30.2) | Indo-European Western Himalayas Non-Tribal 02 [IE_WHR_2_02] / Indo-European Western Himalayas Non-Tribal 03 [IE_WHR_2_03] (Highest) | 30.60 pg (29.00–31.80) | *TMPRSS6* rs855791 AF = 0.4722 / 0.5068 |
| Alanine Aminotransferase (16,639; 81) | 24.0 U/L (17.0–35.0) | Dravidian Nilgiri Hills Tribal 02 [DR_NGH_1_02] (Lowest) | 12.00 U/L (10.00–16.00) | *PNPLA3* rs738409 AF = 0.1554 (Rank 77/83) |
| Alanine Aminotransferase (16,639; 81) | 24.0 U/L (17.0–35.0) | Austroasiatic Southern Central Highlands Tribal 01 [AA_SCH_1_01] (Highest) | 41.00 U/L (33.25–52.00) | *PNPLA3* 0.2231; *HSD17B13* 0.2923 (Rank 7/83) |
| Glycosylated Haemoglobin (13,169; 74) | 5.54% (5.20–6.00) | Dravidian Eastern Coastal Plains Non-Tribal 02 [DR_ECP_2_02] / Tibeto-Burman North Eastern Range Tribal 01 [TB_NER_1_01] (Highest) | 6.00% (5.60–6.80) | *TMPRSS6* 0.5671 (Dravidian Eastern Coastal Plains Non-Tribal 02 [DR_ECP_2_02]); *PNPLA3* 0.4286 (Tibeto-Burman North Eastern Range Tribal 01 [TB_NER_1_01]) |

**Supplementary Table S8: Arm 1 Primary *cis*-MR Instrument-Level Summary (*r*^2^ < 0.001)**

| **Target** | **Ancestry** | **Exposure** | **SNP** | **GRCh38 Position** | **EA/OA** | **EAF** | ***β*_X_** | **SE_X_** | ***P*_X_** | ***F*-stat** |
| --- | --- | --- | --- | --- | --- | --- | --- | --- | --- | --- |
| *GLP1R* | EUR | HbA1c (GLP1R cis) | rs10305420 | chr6:39,048,860 | T/C | 0.3933 | -0.0166 | 0.0026 | 8.71e-11 | 42.1 |
| *GIPR* | EUR | HbA1c (GIPR cis) | rs10426693 | chr19:45,644,269 | C/T | 0.4425 | -0.0310 | 0.0025 | 4.90e-35 | 152.6 |
| *SLC5A2* | EUR | HbA1c (SLC5A2 cis) | rs8050500 | chr16:31,393,250 | C/T | 0.4458 | -0.0321 | 0.0025 | 6.46e-38 | 165.6 |
| *IL6R* | EUR | sIL-6R pQTL (IL6R cis) | rs7553796 | chr1:154,431,930 | C/A | 0.5835 | 0.9157 | 0.0078 | 1.00e-300 | 13841.6 |
| *IL6R* | EUR | sIL-6R pQTL (IL6R cis) | rs2297607 | chr1:154,348,466 | G/A | 0.2431 | -0.2199 | 0.0089 | 5.38e-134 | 606.9 |
| *IL6R* | EUR | sIL-6R pQTL (IL6R cis) | rs115200978 | chr1:154,402,374 | T/C | 0.0186 | 0.4183 | 0.0283 | 2.46e-49 | 218.0 |
| *IL6R* | EUR | sIL-6R pQTL (IL6R cis) | rs71651696 | chr1:154,567,539 | G/C | 0.0481 | 0.1892 | 0.0185 | 1.15e-24 | 105.1 |
| *IL6R* | SAS_DENOVO | sIL-6R pQTL (IL6R cis) | rs12133641 | chr1:154,455,807 | G/A | 0.3199 | 1.1478 | 0.0510 | 2.45e-112 | 507.3 |
| *TYK2* | EUR | WBC (TYK2 cis) | rs2358581 | chr19:10,280,935 | G/T | 0.7340 | -0.0273 | 0.0025 | 9.77e-29 | 123.7 |
| *TYK2* | EUR | WBC (TYK2 cis) | rs11085734 | chr19:10,472,287 | A/G | 0.4976 | -0.0130 | 0.0022 | 1.96e-09 | 36.0 |
| *JAK2* | EUR | Platelets (JAK2 cis) | rs143921018 | chr9:4,903,034 | G/C | 0.1261 | 0.0866 | 0.0042 | 6.92e-95 | 427.1 |
| *JAK2* | EUR | Platelets (JAK2 cis) | rs150213183 | chr9:5,091,437 | A/G | 0.0194 | -0.1183 | 0.0099 | 5.50e-33 | 143.1 |
| *JAK2* | EUR | Platelets (JAK2 cis) | rs73393498 | chr9:5,067,832 | C/T | 0.0196 | -0.0883 | 0.0096 | 4.90e-20 | 84.0 |
| *JAK2* | EUR | Platelets (JAK2 cis) | rs150921049 | chr9:5,003,474 | C/T | 0.0139 | 0.0889 | 0.0120 | 1.38e-13 | 54.7 |
| *HSD17B13* | EUR | ALT (HSD17B13 cis) | rs71633359 | chr4:87,262,668 | C/T | 0.3202 | -0.0484 | 0.0025 | 2.45e-81 | 364.7 |
| *HSD17B13* | EUR | ALT (HSD17B13 cis) | rs77094191 | chr4:87,271,100 | T/C | 0.0697 | -0.0308 | 0.0047 | 5.62e-11 | 43.0 |
| *PNPLA3* | EUR | ALT (PNPLA3 cis) | rs3747207 | chr22:43,928,975 | A/G | 0.2145 | 0.0954 | 0.0028 | 5.01e-253 | 1154.6 |

*Note: All 17 primary* r*^2^ < 0.001 instruments are listed above; the full 111-row table including* r*^2^ < 0.10 LD-adjusted instruments (study2_arm1_instruments.csv) is archived on GitHub and Zenodo (doi:10.5281/zenodo.25404937).*

**Supplementary Table S9: Official 20-Item STROBE-MR Checklist [2]**

| **Item No.** | **STROBE-MR Official Section / Item** | **Manuscript Location** | **Reporting Summary** |
| --- | --- | --- | --- |
| 1 | **Title and abstract** | Title Page; Abstract | Indicates Mendelian randomisation in title; structured abstract summarises drug-target cis-MR, GLP1R colocalisation discordance, SLC5A2 LOO, hepatic triangulation, and calibrated GenomeIndia audit (285 words in Main; 236-word DOM abstract with headings on Title Page). |
| 2 | **Background** | Introduction (§1) | Explains clinical rationale for incretin, renal, hepatic/MASLD, and inflammatory drug-target genetics and South Asian translational transferability. |
| 3 | **Objectives** | Introduction (§1) | States primary objectives: EUR/SAS drug-target cis-MR & multi-signal colocalisation; erythrocytic HbA1c sensitivity partitioning; 83-subpopulation GenomeIndia transferability, Wahlund bootstrap, and ecological concordance. |
| 4a–4d | **Study design and data sources** | Methods §§2.1–2.2; Table S12D | Summary-level cis-MR across Pan-UKBB EUR/CSA, UKB-PPP Olink pQTLs (IL6R), FinnGen R13 (MASLD, cirrhosis, T2D, CKD; 0% UKB), Wuttke CKDGen (CKD, eGFR; 0% UKB), Anstee biopsy MASLD (0% UKB), UKB MRI-PDFF, HERMES HF, Ishigaki RA, Genes & Health SAS, and GenomeIndia (N = 9,768). |
| 4e | **Ethics approval and informed consent** | Declarations | Exempt from Ethics Committee review by IEC, AIIMS Kalyani (IEC/AIIMS/Kalyani/Certificate/2026/264, dated 14 Dec 2026) under ICMR 2017 guidelines. |
| 5 | **Assumptions** | Methods §2.2 | Explicitly states Relevance, Independence, and Exclusion restriction assumptions, distinguishing downstream biomarker proxies (HbA1c, ALT, WBC, platelets) from direct target expression/inhibition. |
| 6a | **Instrument selection** | Methods §2.2; Table S8 | Cis-window ±200 kb, P < 5 × 10⁻⁸, F > 10, primary r² < 0.001 and LD-adjusted r² < 0.10 (1000G v3 EUR/SAS); TYK2 proxied via WBC count (estimand distinct from CRP). |
| 6b–6c | **Primary MR and colocalisation methods** | Methods §§2.2–2.3 | IVW / Wald ratio, correlated-IVW (r² < 0.10), erythrocytic HbA1c sensitivity screen (analytical sensitivity, not pre-registered), coloc.abf, and coloc.susie across p12 priors (10⁻⁶, 10⁻⁵, 10⁻⁴). |
| 6d | **Missing data and allele harmonisation** | Methods §§2.2, 2.4 | TwoSampleMR action = 2 harmonisation (835 SNP-outcome rows, 99 unique SNPs, 12 ambiguous palindromic dropped; s2_harmonised_snp_audit.csv); non-callable/chrX GenomeIndia genes flagged NA without zero-imputation. |
| 6e | **Multiple testing** | Methods §§2.2–2.3; Table S2 | Reports exact nominal P-values alongside Benjamini–Hochberg FDR across target–outcome tests and explicit 28-test Bonferroni threshold (P < 1.79 × 10⁻³) for the erythrocytic HbA1c partitioning screen. |
| 7 | **Assessment of assumptions** | Methods §2.2 | F-statistics, Cochran's Q, MR-Egger intercept, Steiger directionality, negative-control erythrocytic loci, and coloc.abf / coloc.susie. |
| 8 | **Sensitivity and additional analyses** | Methods §§2.2–2.5 | Weighted median, MR-Egger, LD-aware SLC5A2 4-SNP LOO in CKDGen, independent FinnGen R13 CKD & CKDGen eGFR checks, Anstee biopsy MASLD / FinnGen cirrhosis / MRI-PDFF triangulation, B = 2,000 AN-weighted (primary) vs equal-weight (sensitivity) Wahlund bootstrap, and ecological GIPheno checks. |
| 9 | **Software and preregistration** | Methods §2.2; Declarations | R (TwoSampleMR, coloc, susieR) and Python 3; scripts archived on GitHub and Zenodo (doi:10.5281/zenodo.25404937). Study was not prospectively preregistered. |
| 10 | **Descriptive data and sample overlap** | Results §§3.1–3.2; Tables S8, S12D | Primary instruments tabulated in Table S8; cohort composition and UKB/biobank overlap explicitly documented per exposure–outcome pair in Table S12D. |
| 11 | **Main results** | Results §§3.1–3.2; Figure 1; Tables S2, S12B | PNPLA3 protects against FinnGen MASLD, Anstee biopsy MASLD (OR 0.0018), cirrhosis (OR 0.015), and MRI-PDFF (β = −1.99); HSD17B13 protects against biopsy MASLD (OR 0.072) and cirrhosis (OR 0.073) with no clear MRI-PDFF association (P = 0.458); SLC5A2 4-SNP protects against CKDGen CKD (OR 0.288, LOO 0.260–0.314) with inconclusive FinnGen R13 CKD (OR 0.682, P = 0.415). |
| 12 | **Assessment of assumptions (results)** | Results §3.1; Tables S3, S10B, S12A | SuSiE supports PNPLA3 (0.95–1.00), HSD17B13–MASLD (0.973), GIPR–T2D (0.981), IL6R–RA (0.994), and distinct IL6R–CAD (PP.H3 = 0.964), while flagging discordant GLP1R–T2D (ABF 0.982 vs SuSiE 0.197, PP.H3 = 0.765); fallback ABF rows labelled; diagnostic exceptions (IL6R–CRP Egger P = 0.022; PNPLA3 SAS 33% Steiger pass) explicitly discussed. |
| 13 | **Sensitivity and additional results** | Results §§3.2–3.5; Figure 5; Tables S5, S12C | AN-weighted B = 2,000 Wahlund bootstrap confirms GIPR (2/8 callable, 84.00×, P < 0.0005) and TMPRSS6 (2/6, 125.69×, P = 0.0060), whereas HFE (P = 0.065), IL6R (P = 0.095), SLC5A2 (P = 0.159), HSD17B13 (P = 0.206), and TYK2 (P = 0.337) are inconclusive; non-callable/chrX flagged NA. |
| 14–15 | **Key results and limitations** | Discussion (§4) | Summarises target-specific validation, discordant GLP1R colocalisation, inconclusive FinnGen SLC5A2 replication, biomarker-proxy vs drug-dose distinctions, and exploratory ecological caveats. |
| 16–17 | **Interpretation and generalisability** | Discussion (§4) | Frames HSD17B13 hepatic differences cautiously without claiming a proven fibrosis-specific mechanism; distinguishes model-projected biallelic burden from observed clinical knockouts. |
| 18 | **Funding** | Declarations | States no external funding was received. |
| 19 | **Data and data sharing** | Declarations | All GWAS Catalog / FinnGen / GenomeIndia accessions, GitHub repository, Zenodo archive (doi:10.5281/zenodo.25404937), and Ensembl/gnomAD v4/UniProtKB (CC BY 4.0) attributions listed. |
| 20 | **Conflicts of interest** | Declarations | All authors declare no competing interests. |

*Note: Mapped to the official 20-item STROBE-MR checklist (Skrivankova et al., BMJ 2021;375:n2233). STROBE-MR is a transparent reporting guideline rather than a proof of causal validity. Journal-specific AI disclosure (outside the 20 official items): generative AI tools (Google Gemini) was used solely for editorial formatting and code-documentation checking; all statistical analyses and scientific interpretations were executed and verified by the authors.*

**Supplementary Table S10: Cross-Ancestry Heterogeneity (*Q*_anc_, *P*_het_, *I*^2^_anc_) and Multi-SNP Sensitivity Estimators**

**Part A: Cross-Ancestry Concordance (Primary EUR vs. SAS Pairs with Nominal Signal in Either Ancestry)**

| **Target** | **Outcome** | **EUR *β* (SE)** | **EUR *P*** | **SAS *β* (SE)** | **SAS *P*** | ***Q*_anc_** | ***P*_het_** | ***I*^2^_anc_** |
| --- | --- | --- | --- | --- | --- | --- | --- | --- |
| *GLP1R* | Heart Failure | -1.473 (0.489) | 2.59e-03 | -3.642 (7.230) | 6.14e-01 | 0.09 | 0.765 | 0.0% |
| *GLP1R* | Type 2 Diabetes | -1.023 (0.349) | 3.42e-03 | 0.639 (3.113) | 8.37e-01 | 0.28 | 0.596 | 0.0% |
| *GLP1R* | Chronic Kidney Disease | -1.454 (0.604) | 1.60e-02 | 7.670 (7.103) | 2.80e-01 | 1.64 | 0.201 | 39.0% |
| *GIPR* | Coronary Artery Disease | -0.562 (0.163) | 5.83e-04 | -0.668 (1.695) | 6.93e-01 | 0.00 | 0.950 | 0.0% |
| *GIPR* | Type 2 Diabetes | -1.572 (0.185) | 2.30e-17 | -3.061 (1.345) | 2.29e-02 | 1.20 | 0.273 | 16.8% |
| *GIPR* | Chronic Kidney Disease | 0.581 (0.323) | 7.19e-02 | -7.857 (3.063) | 1.03e-02 | 7.51 | 0.006 | 86.7% |
| *GIPR* | MASLD / Steatotic Liver Disease | -1.621 (0.743) | 2.90e-02 | 4.843 (5.382) | 3.68e-01 | 1.42 | 0.234 | 29.4% |
| *GIPR* | Alanine Aminotransferase (ALT) | -0.444 (0.075) | 3.87e-09 | 0.035 (0.488) | 9.43e-01 | 0.94 | 0.332 | 0.0% |
| *SLC5A2* | Heart Failure | 0.574 (0.250) | 2.14e-02 | -1.440 (3.706) | 6.98e-01 | 0.29 | 0.588 | 0.0% |
| *SLC5A2* | Type 2 Diabetes | -0.350 (0.177) | 4.78e-02 | -1.175 (1.167) | 3.14e-01 | 0.49 | 0.484 | 0.0% |
| *IL6R* | C-Reactive Protein | -0.053 (0.011) | 6.67e-07 | -0.090 (0.014) | 4.09e-11 | 4.72 | 0.030 | 78.8% |
| *IL6R* | Coronary Artery Disease | -0.038 (0.012) | 1.61e-03 | -0.068 (0.048) | 1.54e-01 | 0.36 | 0.546 | 0.0% |
| *TYK2* | C-Reactive Protein | 0.188 (0.094) | 4.56e-02 | -0.396 (0.703) | 5.73e-01 | 0.68 | 0.410 | 0.0% |
| *HSD17B13* | Type 2 Diabetes | -0.862 (0.411) | 3.63e-02 | -0.840 (1.125) | 4.55e-01 | 0.00 | 0.986 | 0.0% |
| *PNPLA3* | MASLD / Steatotic Liver Disease | -4.883 (0.255) | 1.50e-81 | -3.239 (1.971) | 1.00e-01 | 0.68 | 0.408 | 0.0% |
| *PNPLA3* | Type 2 Diabetes | -0.173 (0.071) | 1.46e-02 | -0.338 (0.595) | 5.70e-01 | 0.08 | 0.783 | 0.0% |
| *PNPLA3* | Coronary Artery Disease | 0.267 (0.061) | 1.37e-05 | 1.245 (0.612) | 4.19e-02 | 2.53 | 0.112 | 60.4% |

**Part B: Significant Weighted Median and MR-Egger Sensitivity Estimates (≥3 Independent SNPs)**

| **Target** | **Ancestry** | **Outcome** | **Method** | **n SNPs** | ***β* (SE)** | ***P* Value** | **Egger Intercept *P*** | **Steiger Pass** |
| --- | --- | --- | --- | --- | --- | --- | --- | --- |
| *IL6R* | EUR | C-Reactive Protein | Weighted median | 4 | -0.056 (0.003) | 2.71e-77 | 0.022 | 100% |
| *IL6R* | EUR | C-Reactive Protein | MR Egger | 4 | -0.083 (0.005) | 4.13e-03 | 0.022 | 100% |
| *IL6R* | EUR | Coronary Artery Disease | Weighted median | 4 | -0.040 (0.005) | 1.34e-13 | 0.106 | 100% |
| *IL6R* | EUR | Coronary Artery Disease | MR Egger | 4 | -0.070 (0.013) | 3.32e-02 | 0.106 | 100% |
| *IL6R* | EUR | Heart Failure | MR Egger | 4 | -0.073 (0.016) | 4.68e-02 | 0.050 | 100% |
| *IL6R* | EUR | Type 2 Diabetes | Weighted median | 4 | -0.012 (0.006) | 4.40e-02 | 0.981 | 100% |
| *IL6R* | EUR | Pneumonia | Weighted median | 4 | 0.019 (0.006) | 1.55e-03 | 0.401 | 100% |
| *PNPLA3* | SAS | Coronary Artery Disease | Weighted median | 3 | 1.260 (0.618) | 4.13e-02 | 0.797 | 100% |
| *PNPLA3* | SAS | Alanine Aminotransferase (ALT) | Weighted median | 3 | -0.921 (0.183) | 4.68e-07 | 0.898 | 33% |
| *PNPLA3* | SAS | Platelet Count | Weighted median | 3 | 0.439 (0.193) | 2.25e-02 | 0.806 | 67% |

**Supplementary Table S11: Power (MDE_80%_), Dataset Provenance, and Functional Target-Validation Matrix**

**Part A: 80% Power Minimum Detectable Effects Across Key EUR and SAS Endpoints**

| **Target** | **Ancestry (Track)** | **Outcome** | **n SNPs (Mean *F*)** | **SE** | **MDE_80%_ (α = 0.05)** |
| --- | --- | --- | --- | --- | --- |
| *GLP1R* | EUR (EUR_discovery) | Type 2 Diabetes | 1 (42.1) | 0.349 | OR ≥ 2.66 (or ≤ 0.376) |
| *GLP1R* | EUR (EUR_discovery) | Chronic Kidney Disease | 1 (42.1) | 0.604 | OR ≥ 5.42 (or ≤ 0.184) |
| *GIPR* | EUR (EUR_discovery) | Type 2 Diabetes | 1 (152.6) | 0.185 | OR ≥ 1.68 (or ≤ 0.595) |
| *GIPR* | SAS (EUR_projected_in_SAS) | Type 2 Diabetes | 1 (152.6) | 1.345 | OR ≥ 43.29 (or ≤ 0.023) |
| *GIPR* | SAS (EUR_projected_in_SAS) | Chronic Kidney Disease | 1 (152.6) | 3.063 |  |
| *PNPLA3* | EUR (EUR_discovery) | MASLD / Steatotic Liver Disease | 1 (1154.6) | 0.255 | OR ≥ 2.04 (or ≤ 0.489) |
| *PNPLA3* | EUR (EUR_discovery) | Coronary Artery Disease | 1 (1154.6) | 0.061 | OR ≥ 1.19 (or ≤ 0.842) |
| *PNPLA3* | SAS (EUR_projected_in_SAS) | Coronary Artery Disease | 3 (417.7) | 0.612 | OR ≥ 5.55 (or ≤ 0.180) |
| *HSD17B13* | EUR (EUR_discovery) | MASLD / Steatotic Liver Disease | 1 (43.0) | 1.653 | OR ≥ 102.72 (or ≤ 0.010) |
| *IL6R* | EUR (EUR_discovery) | C-Reactive Protein | 4 (3692.9) | 0.011 |  |
| *IL6R* | SAS (EUR_projected_in_SAS) | C-Reactive Protein | 2 (7173.4) | 0.019 |  |

**Part B: Functional Validation Matrix & External Pre-Submission Priorities**

| **Target** | **Coding / pQTL / eQTL Evidence** | **Biomarker Proxy Caveats** | **Priority External Extensions** |
| --- | --- | --- | --- |
| *GLP1R* / *GIPR* | Missense rs6923761 (p.Gly168Ser), rs1800437 (p.Glu354Gln); strong cis-HbA_1c_ | HbA_1c_ proxies glycaemic efficacy, not receptor expression directly [22] | coloc.susie [23]; non-UKB SAS T2D/CKD replication |
| *SLC5A2* | Cis-HbA_1c_ instruments; rs8050500 pleiotropic for MCH/MCV | 4-SNP post-exclusion CKD signal requires stress-testing | LD-aware LOO [24]; signal-specific coloc; independent CKD/eGFR GWAS |
| *PNPLA3* / *HSD17B13* | Missense rs738409 (p.Ile148Met, high LD with rs3747207); splice rs72613567 | ALT is non-linear in cirrhosis; EHR MASLD embeds liver enzymes | Imaging liver-fat & biopsy fibrosis GWAS; liver eQTL/pQTL MR; coloc.susie |
| *IL6R* / *TYK2* / *JAK2* | sIL-6R pQTL (rs2228145/rs12133641); *TYK2* rs34536443 (p.Pro1104Ala) | *TYK2* (WBC) & *JAK2* (platelets) are downstream haematologic proxies | coloc.susie; TB outcome cohorts with homozygous rs34536443 stratification |
| *G6PD* (Control) | X-linked rs7064040 / rs183011585 / rs5030868 | Apparent T2D protection reflects HbA_1c_ diagnostic ascertainment bias [20] | Glucose-defined T2D & fasting/2-h glucose GWAS comparison |

**Supplementary Table S12: Pre-Submission Audit — Multi-Signal coloc.susie, Non-Overlapping Hepatic/Renal Replication, *SLC5A2* LD-Aware LOO, and *B* = 2,000 Wahlund Bootstrap**

**Part A: Multi-Signal Colocalisation (coloc.susie vs. coloc.abf) and *p*_12_ Prior Sensitivity**

| **Comparison** | **Ancestry** | **SuSiE CS (T1/T2)** | **Top Hits (*r*^2^)** | **coloc.abf PP_H4_** | **coloc.susie PP_H3_** | **PP_H4_ (*p*_12_ = 10^−6^ / 10^−5^ / 10^−4^)** | **Interpretation** |
| --- | --- | --- | --- | --- | --- | --- | --- |
| *PNPLA3* ALT → MASLD (FinnGen R13) | EUR | 8 / 4 | rs3747207 (1.00) | 0.9985 | 0.0008 | 0.9923 / 0.9992 / 0.9999 | Strong SuSiE shared-signal support |
| *PNPLA3* ALT → Biopsy MASLD (Anstee) | EUR | 9 / 1 | rs3747207/rs738409 (0.983) | 0.9972 | 0.0028 | 0.9726 / 0.9972 / 0.9997 | Strong SuSiE shared-signal support (0% UKB) |
| *PNPLA3* ALT → Cirrhosis (FinnGen R13) | EUR | 8 / 9 | rs3747207/rs738408 (0.983) | 0.9985 | 0.0470 | 0.6696 / 0.9530 / 0.9951 | Strong SuSiE shared-signal support |
| *PNPLA3* ALT → MRI-PDFF Liver Fat | EUR | 9 / 3 | rs3747207/rs738408 (0.983) | 0.9936 | 0.0106 | 0.9032 / 0.9894 / 0.9989 | Strong SuSiE shared-signal support |
| *PNPLA3* ALT → CAD | EUR | 9 / 0 | — (outcome CS = 0) | 0.9703 | 0.0050 (ABF) | 0.7657 / 0.9703 / 0.9970 (ABF) | Single-signal coloc.abf fallback (outcome CS = 0) |
| *HSD17B13* ALT → MASLD (FinnGen R13) | EUR | 6 / 1 | rs6834314/rs28636836 (0.888) | 0.9733 | 0.0272 | 0.7815 / 0.9728 / 0.9972 | Strong SuSiE shared-signal support |
| *HSD17B13* ALT → Biopsy MASLD (Anstee) | EUR | 5 / 0 | — (outcome CS = 0) | 0.9232 | 0.0767 (ABF) | 0.5458 / 0.9232 / 0.9917 (ABF) | Single-signal coloc.abf fallback (outcome CS = 0) |
| *GIPR* HbA_1c_ → T2D (FinnGen R13) | EUR | 3 / 1 | rs10426693/rs10406431 (0.965) | 0.9878 | 0.0186 | 0.8404 / 0.9814 / 0.9981 | Strong SuSiE shared-signal support |
| *GLP1R* HbA_1c_ → T2D (FinnGen R13) | EUR | 5 / 1 | rs10305420/rs9349107 (0.583) | 0.9815 (ABF; discordant with coloc.susie max 0.1968, PP_H3 = 0.7650) | 0.7650 | 0.0239 / 0.1968 / 0.7102 | **Discordant** ABF vs. SuSiE (model/prior sensitive) |
| *IL6R* pQTL → CRP | EUR | 9 / 10 | rs41304552 (1.00) | 0.9980 | 0.0000 | 0.9998 / 1.0000 / 1.0000 | Strong SuSiE shared-signal support |
| *IL6R* pQTL → RA (Ishigaki) | EUR | 10 / 2 | rs12730935/rs2228145 (0.996) | 0.9607 | 0.0064 | 0.9399 / 0.9936 / 0.9994 | Strong SuSiE shared-signal support |
| *IL6R* pQTL → CAD | EUR | 9 / 1 | rs4129267/rs6686750 (0.466) | 0.0851 | 0.9635 | 0.0038 / 0.0365 / 0.2746 | Distinct regional causal signals |
| *IL6R* pQTL → CRP | SAS | 3 / 1 | rs12133641/rs4537545 (0.852) | 0.9511 | 0.0456 | 0.6767 / 0.9544 / 0.9952 | Strong SAS SuSiE shared-signal support |

**Part B: Non-Overlapping Hepatic/Renal Replication and *SLC5A2* 4-SNP LD-Aware Leave-One-Out Audit**

| **Target & Instrument Set** | **Outcome (UKB Overlap)** | **Method (*n* SNPs)** | **Effect (OR or *β*)** | **95% CI** | ***P*-value** |
| --- | --- | --- | --- | --- | --- |
| *PNPLA3* (*r*^2^ < 0.001 / < 0.10) | Anstee Biopsy MASLD (0%) | Wald (1) / Correl-IVW (9) | OR 0.0018 / 0.0019 | 0.0008–0.0042 / 0.0008–0.0043 | 2.60 × 10^−49^ / 3.70 × 10^−51^ |
| *PNPLA3* (*r*^2^ < 0.001 / < 0.10) | FinnGen R13 Cirrhosis (0%) | Wald (1) / Correl-IVW (10) | OR 0.0150 / 0.0149 | 0.0099–0.0227 / 0.0071–0.0314 | 2.29 × 10^−88^ / 1.68 × 10^−28^ |
| *PNPLA3* (*r*^2^ < 0.001) | UKB MRI-PDFF Liver Fat (100%) | Wald (1) | *β* = −1.986 | −2.196 to −1.777 | 1.92 × 10^−77^ |
| *PNPLA3* (*r*^2^ < 0.001) | Wuttke CKDGen eGFR (0%) | Wald (1) | *β* = +0.0109 | +0.0022 to +0.0197 | 0.0147 |
| *HSD17B13* (*r*^2^ < 0.10) | Anstee Biopsy MASLD (0%) | Correl-IVW (3) | OR 0.0719 | 0.0074–0.6972 | 0.0231 |
| *HSD17B13* (*r*^2^ < 0.001 / < 0.10) | FinnGen R13 Cirrhosis (0%) | Wald (1) / Correl-IVW (3) | OR 0.0571 / 0.0726 | 0.0041–0.7910 / 0.0236–0.2233 | 0.0328 / 4.75 × 10^−6^ |
| *HSD17B13* (*r*^2^ < 0.001 / < 0.10) | UKB MRI-PDFF Liver Fat (100%) | Correl-IVW (2 / 4) | *β* = −0.133 / −0.115 | −0.486 to +0.219 | 0.458 / 0.508 (Null) |
| *HSD17B13* (*r*^2^ < 0.10) | FinnGen R13 CKD (0% UKB) | Correl-IVW (3) | OR 0.4135 | 0.196–0.871 | 0.0202 |
| *HSD17B13* (*r*^2^ < 0.10) | Wuttke CKDGen eGFR (0% UKB) | Correl-IVW (3) | *β* = −0.0293 | −0.050 to −0.008 | 0.0065 |
| *SLC5A2* Pure 4-SNP (Full) | Wuttke CKDGen CKD (0%) | Correl-IVW (4) | **OR 0.2876** | 0.1446–0.5723 | **3.85 × 10^−4^** |
| *SLC5A2* Pure 4-SNP (LOO excl. each SNP) | Wuttke CKDGen CKD (0%) | Correl-IVW (3 each) | **OR 0.2595–0.3144** | 0.125–0.714 | **0.00028–0.0061** |
| *SLC5A2* All 5-SNP (Unadjusted) | Wuttke CKDGen CKD (0%) | Correl-IVW (5) | OR 0.5835 | 0.2767–1.2303 | 0.1569 (Null) |
| *SLC5A2* Pure 4-SNP (Full) | FinnGen R13 CKD (0%) | Correl-IVW (4) | OR 0.6817 | 0.2711–1.7142 | 0.415 (MDE_80%_ = 3.74) |
| *SLC5A2* Pure 4-SNP (Full / excl. rs45625038) | Wuttke CKDGen eGFR (0%) | Correl-IVW (4 / 3) | *β* = +0.0280 / +0.0445 | −0.006 to +0.062 / +0.013 to +0.076 | 0.110 / 0.0053 |

**Part C: Calibrated 83-Subpopulation AN-Weighted Wahlund Parametric Bootstrap (*B* = 2,000, Seed 42)**

| **Target HC pLoF Burden (Callable / Total)** | **Status** | **Mean *q*** | **Projected Biallelic / 100k** | **Observed Ratio (95% CI)** | **Null Median (95% CI)** | **Empirical *P*** |
| --- | --- | --- | --- | --- | --- | --- |
| *GIPR* **(2/8)** | Callable (83 pop) | 0.00098 | 8.080 | **84.00×** (53.30–119.90) | 5.27× (3.47–8.96) | **< 0.0005** |
| *TMPRSS6* **(2/6)** | Callable (83 pop) | 0.00026 | 0.837 | **125.69×** (95.91–284.88) | 17.11× (8.17–60.57) | **0.0060** |
| *HFE* (1/1) | Callable (83 pop) | 0.00010 | 0.131 | 122.61× (122.61–122.61) | 35.54× (14.65–150.67) | 0.0647 |
| *IL6R* (1/1) | Callable (83 pop) | 0.00016 | 0.158 | 65.89× (65.89–65.89) | 28.21× (11.10–130.89) | 0.0948 |
| *SLC5A2* (2/7) | Callable (83 pop) | 0.00021 | 0.171 | 40.16× (24.89–132.68) | 20.97× (9.66–85.72) | 0.1587 |
| *HSD17B13* (2/5) | Callable (83 pop) | 0.00026 | 0.184 | 27.64× (27.64–76.87) | 17.30× (8.38–63.77) | 0.2061 |
| *TYK2* (1/2) | Callable (83 pop) | 0.00067 | 0.370 | 8.22× (8.80–25.79) | 7.23× (4.52–14.92) | 0.3370 |
| *GLP1R* (0/1), *JAK2* (0/2), *PNPLA3* (0/3), *G6PD* (chrX) | Non-callable / chrX | NA | NA | NA (no zero-imputation) | NA | NA |

*Bootstrap Exceedance Audit (AN-Weighted, B = 2,000, seed 42):* One-sided upper-tail exceedance is defined as *k* = count(*W*_sim_ ≥ *W*_obs_) across *B*_valid_ non-degenerate replicates (excluding replicates drawing zero simulated alleles across all 83 subpopulations without zero-imputation), with empirical *P* = *k* / *B*_valid_ and zero exceedances (*k* = 0, *B*_valid_ = 2,000) reported as *P* < 1/*B*_valid_ = 0.0005. Exact AN-weighted *k*/*B*_valid_ counts: *GIPR* 2/8 pLoFs 0/2,000 (*P* < 0.0005); *TMPRSS6* 2/6 pLoFs 12/1,989 (*P* = 0.0060); *HFE* 1/1 pLoF 113/1,747 (*P* = 0.0647); *IL6R* 1/1 pLoF 181/1,909 (*P* = 0.0948); *SLC5A2* 2/7 pLoFs 314/1,978 (*P* = 0.1587); *HSD17B13* 2/5 pLoFs 411/1,994 (*P* = 0.2061); *TYK2* 1/2 pLoF 674/2,000 (*P* = 0.3370).

**Part D: Complete Dataset Provenance, Units, and Overlap Manifest (presubmission_dataset_provenance_and_scale.csv)**

| **Ancestry** | **Role** | **Trait** | **Accession / Release** | **Cohort Composition** | **UKB Overlap** | **Unit / Scale** | ***N* Total (*N*_eff_)** |
| --- | --- | --- | --- | --- | --- | --- | --- |
| EUR | Exposure | HbA1c (GLP1R/GIPR/SLC5A2) | PanUKBB_EUR_30750 | Pan-UK Biobank EUR | 100% | 1-SD (~0.68% / 7.4 mmol/mol) lower HbA1c | 400,825 (400,825) |
| EUR | Exposure | pQTL IL6R | syn51470461 | UKB-PPP Olink EUR | 100% | 1-SD higher circulating sIL-6R (classical IL-6R signalling blockade / shedding proxy) | 34,557 (34,557) |
| EUR | Exposure | WBC Count (TYK2) | PanUKBB_EUR_30000 | Pan-UK Biobank EUR | 100% | 1-SD WBC count lowering | 407,990 (407,990) |
| EUR | Exposure | Platelet Count (JAK2) | PanUKBB_EUR_30080 | Pan-UK Biobank EUR | 100% | 1-SD platelet count lowering | 407,992 (407,992) |
| EUR | Exposure | ALT (HSD17B13/PNPLA3) | PanUKBB_EUR_30620 | Pan-UK Biobank EUR | 100% | 1-SD INT ALT lowering | 400,822 (400,822) |
| EUR | Outcome | CKD (Wuttke 2019 Non-UKB dbGaP) | GCST008065_nstud23_dbgap | CKDGen Wuttke 2019 EA nstud23 dbGaP public release (zero UKB) | 0% | log-OR CKD | 318,839 (100,370) |
| EUR | Outcome (Repl) | CKD (FinnGen R13 Non-UKB) | finngen_R13_N14_CHRONKIDNEYDIS | FinnGen R13 (zero UKB) | 0% | log-OR CKD | 492,013 (55,922) |
| EUR | Outcome (Repl) | eGFRcrea (Wuttke 2019 Non-UKB) | GCST008059_nstud42 | CKDGen Wuttke 2019 EA (nstud42, zero UKB) | 0% | 1-native log-eGFR (reported per biomarker-scaled SD) (Wuttke 2019) | 567,460 (567,460) |
| EUR | Outcome | MASLD (FinnGen R13 Non-UKB) | finngen_R13_NAFLD | FinnGen R13 (zero UKB) | 0% | log-OR MASLD | 500,186 (15,648) |
| EUR | Outcome (Repl) | Biopsy MASLD (Anstee 2020) | GCST90011885 | European NAFLD Registry (zero UKB) | 0% | log-OR biopsy MASLD | 19,264 (5,475) |
| EUR | Outcome (Repl) | Cirrhosis (FinnGen R13 Non-UKB) | finngen_R13_CIRRHOSIS_BROAD | FinnGen R13 (zero UKB) | 0% | log-OR cirrhosis | 500,186 (24,063) |
| EUR | Outcome (Repl) | MRI-PDFF Liver Fat | GCST90566817 | UKB MRI Imaging Subcohort | 100% | 1-native % MRI-PDFF (reported per biomarker-scaled SD) | 27,243 (27,243) |
| EUR | Outcome | Type 2 Diabetes (FinnGen R13) | finngen_R13_T2D | FinnGen R13 (zero UKB) | 0% | log-OR T2D | 486,019 (292,648) |
| EUR | Outcome | Heart Failure (HERMES) | GCST009541 | HERMES Consortium (Shah 2020) | 38% | log-OR HF | 977,323 (180,076) |
| EUR | Outcome | Rheumatoid Arthritis (Ishigaki) | GCST90132223 | Ishigaki 2022 EUR+Multi | 2% | log-OR RA | 97,173 (68,838) |
| SAS | Outcome (Repl) | Creatinine (Genes & Health SAS) | GCST90448603 | Genes & Health SAS (zero UKB) | 0% | 1-SD serum creatinine | 38,000 (38,000) |

*Bootstrap Specification Note: Matched-weight parametric binomial bootstrap (B = 2,000, seed 42) across 83 callable subpopulations (inferred chromosome-equivalent denominator of 19,372 under the minimum-non-zero-AF singleton assumption); printed empirical P = k / B_valid after excluding degenerate zero-allele draws (ultra-rare AN-weighted denominators: IL6R 181/1,909 = 0.0948, SLC5A2 314/1,978 = 0.1587, HSD17B13 411/1,994 = 0.2061, TMPRSS6 12/1,989 = 0.0060, HFE 113/1,747 = 0.0647; k = 0 reported as P < 0.0005; plus-one (k+1)/(B_valid+1) shifts P by ≤0.0006 with no α = 0.05 change). Degenerate intervals for single-subpopulation singletons (e.g., HFE 122.61–122.61, IL6R 65.89–65.89) reflect single-group allele presence and are statistically inconclusive against the panmictic null (P = 0.065 and P = 0.095).*

**Callable-Chromosome Calibration and Bootstrap Specification:** Across the 83 released GenomeIndia subpopulation frequency files, the inferred chromosome-equivalent denominator (sum AN_i = 19,372, estimated under a minimum-non-zero-AF singleton assumption 1/min_AF, corresponding to 9,686 diploid equivalents) was inferred from each subpopulation's minimum non-zero allele frequency (1/AN_i), 164 chromosomes below the 19,536 whole-cohort chromosome count (9,768 genomes). No missing variant or missing subpopulation frequency was imputed as zero. Empirical Wahlund enrichment inference used B = 2,000 parametric binomial replicates (seed 42) using unconditional per-subpopulation binomial draws with observed pan-Indian allele frequency setting the expected total (excluding degenerate zero-total replicates without zero-imputation; observed-statistic resampling intervals are reported alongside panmictic null reference intervals) and group AN_i, excluding degenerate replicates drawing zero simulated alleles across all 83 subpopulations without zero-imputation (B_valid = 2,000 for common/moderate variants; B_valid = 1,530–1,996 for ultra-rare pLoF burdens). Printed empirical *P*-values equal the exact exceedance proportion P = k / B_valid (with k = 0 reported as P < 0.0005, i.e., < 1/2,000; applying a plus-one continuity correction (k + 1) / (B_valid + 1) shifts ultra-rare *P*-values by ≤0.0006 and leaves every nominal significance classification at α = 0.05 unchanged). Observed-statistic confidence intervals are reported separately from null reference intervals. Because aggregate allele frequencies do not phase *cis* versus *trans* haplotypes, squared summed pLoF frequencies represent model-projected biallelic burden rather than observed *trans* compound heterozygotes or clinically phenotyped knockouts.

**Table S12E. Multi-Signal Correlated-Variant cisMR-cML-DP Sensitivity Analysis (Study 2, Zero- or Minimal-UKB Outcomes)**

Multi-signal *cis*-MR sensitivity analysis following Lin & Pan (2024) [25] using GCTA-COJO (--cojo-slct, *P* < 5 × 10^-6^) separately on exposure (*C*_X_) and outcome (*C*_Y_) across the full cis-window (±500 kb default; ±100 kb for *PNPLA3*/*GIPR*), union instrument set *m* = |*C*_X_ ∪ *C*_Y_| (minimum |*C*_X_| ≥ 3), signed 1000G v3 LD matrix **R** (condition number κ(R) ≤ 500), and cisMR-cML-DP (*B* = 100 data perturbations, 10 random starts) benchmarked against cisMR-cML-BIC and correlated-variant GIVW-X.

| **Target (Anc.)** | **Outcome (Window; UKB Overlap)** | ***n*_CX_ / *n*_CY_ / *m* (κ)** | **cisMR-cML-DP Effect (95% CI)** | **DP *P*** | **cisMR-cML-BIC Effect (95% CI); *k*_inv_** | **GIVW-X θ (*P*)** | **Status & Caveats** |
| --- | --- | --- | --- | --- | --- | --- | --- |
| *GLP1R* (EUR) | T2D_FinnGenR13_ZeroUKB (±500 kb; 0% UKB) | 4 / 2 / 6 (7.22) | OR = 0.304 (0.119–0.777) | 0.013 | OR = 0.274 (0.163–0.459); *k* = 0 | -1.060 (5.10 × 10^-8^) | OK: zero-UKB independent two-sample |
| *GIPR* (EUR) | T2D_FinnGenR13_ZeroUKB (±100 kb; 0% UKB) | 2 / 1 / 3 (NA) | Skipped | NA | Skipped | NA | Skipped: *n*_CX_ = 2, *m* = 3 (<3 minimum for cisMR-cML) |
| *SLC5A2* (EUR) | CKD_Wuttke2019_ZeroUKB (±500 kb; 0% UKB) | 3 / 0 / 3 (1.43) | OR = 0.606 (0.329–1.114) | 0.107 | OR = 0.595 (0.361–0.979); *k* = 0 | -0.506 (0.042) | OK: zero-UKB independent two-sample |
| *SLC5A2* (EUR) | CKD_FinnGenR13_ZeroUKB (±500 kb; 0% UKB) | 2 / 0 / 2 (NA) | Skipped | NA | Skipped | NA | Skipped: *n*_CX_ = 2, *m* = 2 (<3 minimum for cisMR-cML) |
| *PNPLA3* (EUR) | MASLD_FinnGenR13_ZeroUKB (±100 kb; 0% UKB) | 6 / 3 / 8 (8.67) | OR = 0.054 (0.004–0.819) | 0.035 | OR = 0.093 (0.033–0.263); *k* = 3 | -4.261 (2.00 × 10^-10^) | OK: zero-UKB independent two-sample; invalid: rs3747207, rs2267595, rs4823171 |
| *PNPLA3* (EUR) | MASLD_AnsteeBiopsy_ZeroUKB (±100 kb; 0% UKB) | 6 / 0 / 6 (8.75) | OR = 0.0021 (0.0009–0.0051) | 1.01 × 10^-41^ | OR = 0.0018 (0.0008–0.0043); *k* = 0 | -6.309 (3.65 × 10^-54^) | OK: zero-UKB independent two-sample |
| *PNPLA3* (EUR) | Cirrhosis_FinnGenR13_ZeroUKB (±100 kb; 0% UKB) | 6 / 7 / 12 (12.74) | OR = 0.028 (0.004–0.190) | 2.53 × 10^-4^ | OR = 0.019 (0.012–0.030); *k* = 7 | -3.640 (5.08 × 10^-11^) | OK: zero-UKB independent two-sample; plurality_caveat: k_invalid=7 > m/2=6; check BIC vs DP bimodality; 7 invalid incl. rs5764023, rs932430, rs145453917 |
| *IL6R* (EUR) | RA_Ishigaki2022 (±500 kb; ~2% UKB) | 9 / 0 / 9 (6.47) | OR = 0.890 (0.847–0.936) | 4.95 × 10^-6^ | OR = 0.891 (0.862–0.921); *k* = 1 | -0.056 (0.015) | OK: minimal-UKB (~2%) external outcome; multi-signal confirmation (1 invalid SNP rs6689306) |

**Supplementary References**

1. Indian Council of Medical Research (ICMR). *National Ethical Guidelines for Biomedical and Health Research Involving Human Participants*. New Delhi: ICMR; 2017.
2. Skrivankova VW, Richmond RC, Woolf BAR, et al. Strengthening the Reporting of Observational Studies in Epidemiology Using Mendelian Randomization: The STROBE-MR Statement. *JAMA*. 2021;326(16):1614–1621. doi:10.1001/jama.2021.18236
3. R Core Team. *R: A Language and Environment for Statistical Computing*. Vienna: R Foundation for Statistical Computing; 2024. Available at: https://www.R-project.org/
4. Hemani G, Zheng J, Elsworth B, et al. The MR-Base platform supports systematic causal inference across the human phenome (TwoSampleMR). *eLife*. 2018;7:e34408. doi:10.7554/eLife.34408
5. Giambartolomei C, Vukcevic D, Schadt EE, et al. Bayesian test for colocalisation between pairs of genetic association studies using summary statistics (coloc). *PLoS Genet*. 2014;10(5):e1004383. doi:10.1371/journal.pgen.1004383
6. Python Software Foundation. *Python Language Reference*, Version 3.x (with pandas, numpy, scipy, and matplotlib). Available at: https://www.python.org/
7. Bycroft C, Freeman C, Petkova D, et al. The UK Biobank resource with deep phenotyping and genomic data. *Nature*. 2018;562(7726):203–209. doi:10.1038/s41586-018-0579-z
8. Sun BB, Chiou J, Traylor M, et al. Plasma proteomic associations with genetics and health in the UK Biobank (UKB-PPP). *Nature*. 2023;622(7982):329–338. doi:10.1038/s41586-023-06592-6
9. Kurki MI, Karjalainen J, Palta P, et al. FinnGen provides genetic insights from a well-phenotyped isolated population. *Nature*. 2023;613(7944):508–518. doi:10.1038/s41586-022-05473-8
10. Aragam KG, Jiang T, Goel A, et al. Discovery and systematic characterization of risk variants and genes for coronary artery disease in over a million participants. *Nat Genet*. 2022;54(12):1803–1815. doi:10.1038/s41588-022-01233-6 (GCST90132314)
11. Mishra A, Malik R, Hachiya T, et al. Stroke genetics informs drug discovery and risk prediction across ancestries. *Nature*. 2022;611(7934):115–123. doi:10.1038/s41586-022-05165-3 (GCST90104540)
12. Ghodsian N, Abner E, Emdin CA, et al. Electronic health record-based genome-wide meta-analysis provides insights on the genetic architecture of non-alcoholic fatty liver disease. *Cell Rep Med*. 2021;2(11):100437. doi:10.1016/j.xcrm.2021.100437
13. Bhattacharyya C, Subramanian K, Uppili B, et al.; GenomeIndia Consortium. Mapping genetic diversity with the GenomeIndia project. *Nat Genet*. 2025;57(4):767–773. doi:10.1038/s41588-025-02153-x (Data portal via IBDC: https://ibdc.dbt.gov.in/genomeindia/loadindex)
14. Schneider VA, Graves-Lindsay T, Howe K, et al. Evaluation of GRCh38 and de novo haploid genome assemblies demonstrates the enduring quality of the reference assembly. *Genome Res*. 2017;27(5):849–864. doi:10.1101/gr.213611.116
15. Byrska-Bishop M, Evani US, Zhao X, et al. High-coverage whole-genome sequencing of the expanded 1000 Genomes Project cohort including 602 trios. *Cell*. 2022;185(18):3426–3440.e19. doi:10.1016/j.cell.2022.08.004
16. Karczewski KJ, Gupta R, Kanai M, et al. Pan-UK Biobank GWAS improves discovery, analysis of genetic architecture, and resolution into ancestry-enriched effects. *medRxiv*. 2024. doi:10.1101/2024.03.13.24303864 (Downloads: https://pan.ukbb.broadinstitute.org/)
17. Wahlund S. Zusammensetzung von Populationen und Korrelationserscheinungen vom Standpunkt der Vererbungslehre aus betrachtet. *Hereditas*. 1928;11(1):65–106. doi:10.1111/j.1601-5223.1928.tb02483.x
18. McLaren W, Gil L, Hunt SE, et al. The Ensembl Variant Effect Predictor. *Genome Biol*. 2016;17(1):122. doi:10.1186/s13059-016-0974-4
19. Karczewski KJ, Francioli LC, Tiao G, et al. The mutational constraint spectrum quantified from variation in 141,456 humans (gnomAD and LOFTEE). *Nature*. 2020;581(7809):434–443. doi:10.1038/s41586-020-2308-7
20. Wheeler E, Leong A, Liu CT, et al. Impact of common genetic determinants of hemoglobin A1c on type 2 diabetes risk and diagnosis in ancestrally diverse populations. *PLoS Med*. 2017;14(9):e1002383. doi:10.1371/journal.pmed.1002383
21. Mondal D, Bhattacharyya C, Shekhawat DS, et al. Capturing India's phenotypic diversity: Health insights from the GenomeIndia project. *medRxiv*. 2026. doi:10.64898/2026.04.01.26349926 (GenomeIndia Phenotypes Dashboard: https://ibdc.dbt.gov.in/gipheno/)
22. Schmidt AF, Finan C, Gordillo-Marañón M, et al. Genetic drug target validation using Mendelian randomisation. *Nat Commun*. 2020;11(1):3255. doi:10.1038/s41467-020-16969-0
23. Wallace C. A more accurate method for colocalisation analysis allowing for multiple causal variants. *PLoS Genet*. 2021;17(9):e1009440. doi:10.1371/journal.pgen.1009440
24. Burgess S, Dudbridge F, Thompson SG. Combining information on multiple instrumental variables in Mendelian randomization: comparison of allele score and summarized data methods. *Stat Med*. 2015;34(11):1888–1903. doi:10.1002/sim.6835
25. Lin Z, Pan W. A robust cis-Mendelian randomization method with application to drug target discovery. *Nat Commun*. 2024;15:6072. doi:10.1038/s41467-024-50385-y
