## Supplementary material for "Multi-Ancestry Drug-Target Mendelian Randomisation and 83-Subpopulation GenomeIndia Translational Audit of Incretin, Hepatic, and Inflammatory Therapeutic Targets": STROBE MR Checklist

**STROBE-MR Checklist: Incretin, Hepatic & Inflammatory Drug-Target MR & GenomeIndia Audit**

STROBE-MR Checklist (Skrivankova et al., JAMA 2021; BMJ 2021)

**Manuscript Title:** Multi-Ancestry Drug-Target Mendelian Randomisation and 83-Subpopulation GenomeIndia Translational Audit of Incretin, Hepatic, and Inflammatory Therapeutic Targets **Authors:** Soumyajit Mondal, MBBS^1^; Atanu Kumar Dutta, MD^1*^ **Affiliation:** ^1^Department of Biochemistry, All India Institute of Medical Sciences (AIIMS) Kalyani, Kalyani 741245, West Bengal, India (atanu.biochem@aiimskalyani.edu.in | ORCID: 0000-0002-8413-3454). **Ethics Waiver:** Exempt from Ethics Committee review by the Institutional Ethics Committee (IEC), AIIMS Kalyani (IEC/AIIMS/Kalyani/Certificate/2026/264, dated 14 December 2026). **Code Repository: https://github.com/atanubiochem-stack/multiancestry-mr-genomeindia-incretin-jakstat-masld (Zenodo DOI: 10.5281/zenodo.25404937)** **Reference Standard:** Skrivankova VW, Richmond RC, Woolf BAR, et al. Strengthening the Reporting of Observational Studies in Epidemiology Using Mendelian Randomization: The STROBE-MR Statement. *JAMA*. 2021;326(16):1614–1621 (doi:10.1001/jama.2021.18236) and Explanation & Elaboration (*BMJ*. 2021;375:n2233; doi:10.1136/bmj.n2233).

**Completed STROBE-MR Checklist (Items 1–20 with Full Sub-Items)**

| **Item** | **Section / Topic** | **STROBE-MR Recommendation** | **Manuscript Location & Specific Details** |
| --- | --- | --- | --- |
| **1** | Title and abstract | Indicate Mendelian randomization (MR) as the study's design in the title and/or the abstract if that is a main purpose of the study. | Title Page & Abstract (p. 1–2): Specifies 'Multi-Ancestry Drug-Target Mendelian Randomisation' in title, running title, keywords, and structured Abstract. |
| **2** | Introduction — Background | Explain the scientific background and rationale for the reported study. What is the exposure? Is a potential causal relationship plausible? Justify why MR is helpful. | Section 1 (Introduction): Details South Asian T2D, CAD, MASLD, and anaemia/haemoglobinopathy burden; GLP-1/GIP/SGLT2, *PNPLA3*/*HSD17B13*, and *IL6R*/*TYK2*/*JAK2* pathways; and rationale for erythrocytic HbA_1c_ partitioning + 83-subpopulation GenomeIndia audit. |
| **3** | Introduction — Objectives | State specific objectives clearly, including pre-specified causal hypotheses and relation to companion series studies. | Section 1 (Introduction, final paragraphs): Defines Arm 1 (cis-MR, colocalisation, SAS evaluation, erythrocytic HbA_1c_ partitioning) and Arm 2 (GenomeIndia 83-subpopulation AF, Wahlund, cis-LD audit), cross-referencing companion Studies 1 and 3. |
| **4** | Methods — Study design and data sources | Present key elements of study design and data sources: settings, eligibility, units, overlap, and ethics. | Sections 2.1–2.5 & Suppl. Tables S1, S8, S11, S12D: Lists GRCh38 ±100–250 kb windows, GWAS Catalog, UKB, UKB-PPP, FinnGen, CARDIoGRAMplusC4D, GIGASTROKE, Ghodsian MASLD, Pan-UKBB SAS (*N*≈8,849), GenomeIndia (*N*=9,768), and GIPheno (*N*=17,777). UKB overlap (~38% in HERMES HF; ~2% in Ishigaki RA; 0% in FinnGen R13, Wuttke CKDGen, Anstee biopsy MASLD, and Genes & Health SAS) and IEC exemption (IEC/AIIMS/Kalyani/Certificate/2026/264) stated. |
| **5** | Methods — Assumptions | Explicitly state the three core IV assumptions and assumptions of biomarker-instrumented cis-MR and colocalisation. | Sections 2.2–2.3: States core IV assumptions, clarifies biomarker-instrumented cis-MR (HbA_1c_, ALT, WBC, platelets, sIL-6R proxy biomarker perturbation rather than direct tissue expression), erythrocytic pleiotropy screening, and coloc.abf single-causal-variant assumption. |
| **6a** | Methods — Statistical methods: main analysis | Describe handling of quantitative variables, units, and orientation. | Section 2.2 & Table S2 footnote: UKB/Pan-UKBB/UKB-PPP traits in 1-SD INT units; external outcomes retain native scales (log-eGFR, % MRI-PDFF, log-OR); oriented to biomarker-lowering cis-alleles (or sIL-6R-raising for *IL6R* blockade). |
| **6b** | Methods — Statistical methods: IV selection | Describe IV selection criteria (cis-window, P-value, F-statistic, LD clumping, palindromic SNPs). | Section 2.2, Suppl. Method S1, & Table S8: ±100–250 kb cis-windows, *P* < 5×10^−8^, *F* > 10, LD clumping *r*^2^ < 0.001 (primary) and *r*^2^ < 0.10 (LD-adjusted) in 1000 Genomes EUR/SAS; palindromic SNPs (EAF 0.42–0.58) excluded under primary action = 2 harmonisation (835 SNP-outcome rows across 99 unique SNPs, 12 ambiguous palindromic variants dropped; s2_harmonised_snp_audit.csv). |
| **6c** | Methods — Statistical methods: primary estimator | Describe primary MR estimators. | Section 2.2: Wald ratio (1-SNP) and IVW (TwoSampleMR), plus LD-adjusted IVW (*r*^2^ < 0.10) via MendelianRandomization::mr_ivw(correl = TRUE). |
| **6d** | Methods — Statistical methods: cross-ancestry, coloc, HbA1c partitioning & GenomeIndia | Describe additional analyses. | Sections 2.2–2.4: Cross-ancestry *Q*_anc_, *P*_het_, and *I*^2^_anc_ = max(0, (*Q*_anc_−1)/*Q*_anc_)×100%; coloc.abf (priors 10^−4^/10^−5^; graded PP_H4_ ≥ 0.80 strong, 0.50–0.79 moderate, PP_H3_ ≥ 0.50 distinct); 3-tier erythrocytic HbA_1c_ partitioning (All-HbA1c, Glycemic-Pure, Glycemic-Strict); matched-weight equal-subpopulation Wahlund ratios (≥1.00×) + panmictic sampling null. |
| **6e** | Methods — Statistical methods: multiplicity | Describe multiple-testing correction across discovery and partitioning tiers. | Sections 2.2 & 3.2: Benjamini–Hochberg FDR < 0.05 for primary Arm 1; Bonferroni correction across 28 tests (4 outcomes × 7 locus/tier combinations, Table S4; *P* < 1.79×10^−3^). |
| **7** | Methods — Assessment of assumptions & sensitivity analyses | Describe sensitivity analyses and negative/positive controls. | Sections 2.2–2.3 & Suppl. Tables S4, S10: Weighted median, MR-Egger (≥3 SNPs), Steiger directionality, Cochran's *Q*, and erythrocytic negative controls (*TMPRSS6*, *HFE*, *G6PD*). |
| **8** | Methods — Software and pre-registration | Name software/packages and pre-registration status. | Sections 2.2, 2.4 & Declarations: R (TwoSampleMR, MendelianRandomization, coloc), Python (pandas, numpy, scipy, matplotlib), Ensembl VEP/LOFTEE. Not pre-registered; full code archived on GitHub & Zenodo (doi:10.5281/zenodo.25404937). |
| **9** | Results — Descriptive data | Report instrument counts, *F*-statistics, variant identities, and GenomeIndia sample/subpopulation summaries. | Sections 3.1–3.3, Tables 1–2, & Suppl. Tables S1, S8: Mean *F* = 42.1–3,692.9; reconciles *PNPLA3* (rs3747207 MR vs. rs738409 Arm 2), *GLP1R* (rs10305420 MR vs. rs10305492 coloc vs. rs6923761 Arm 2), and *TYK2* (WBC rs2358581 vs. rs34536443 Arm 2). |
| **10** | Results — Main results | Report primary EUR and SAS MR estimates, CIs, *P*-values, FDR, and colocalisation. | Sections 3.1–3.2, Table 1, Figures 1–2, & Suppl. Tables S2–S4: 18 EUR FDR-significant signals; *GLP1R* T2D/HF/nominal CKD (FDR=0.077; CAD PP_H3_=1.00); *GIPR* EUR T2D/ALT & SAS directional T2D (OR 0.047, *P*_het_=0.273, *I*^2^_anc_=16.8%); SAS *GIPR*→CKD log-OR *β*=−7.86 (SE 3.06); *PNPLA3* MASLD/CAD trade-off; *HSD17B13* MASLD; *SLC5A2* CKD unmasking (OR 0.288, *P*=3.85×10^−4^). |
| **11** | Results — Assessment of assumptions & sensitivity analyses | Report sensitivity analyses, negative controls, and power/MDE. | Section 3.2 & Suppl. Tables S4, S10, S11: *TMPRSS6* and *HFE* null for T2D; *G6PD*→T2D (OR 0.301, *P*=5.21×10^−6^) explained as HbA_1c_ diagnostic ascertainment bias; cross-ancestry *Q*/*I*^2^_anc_, weighted median/MR-Egger (Table S10), and MDE_80%_ (Table S11). |
| **12** | Results — Additional analyses | Report GenomeIndia 83-subpopulation audit, matched-weight Wahlund ratios, cis-LD decay, and ecological concordance. | Sections 3.3–3.4, Table 2, Figures 3–5, & Suppl. Tables S5–S7: Reconciled matched equal-weight ratios (all ≥1.00×; *IL6R* 1.09×, *TMPRSS6* 1.04×); calibrated AN-weighted bootstrap (*B*=2,000, *P*=*k*/*B*_valid_, inferred 19,372 chromosome-equivalent denominator) confirming *GIPR* (2/8 pLoFs, 84.00×, *P*<0.0005; AA_NER_1_01 10.27%) and *TMPRSS6* (2/6, 125.69×, *P*=0.0060), while *HFE* (*P*=0.065) and *IL6R* (*P*=0.095) are inconclusive; downgraded *SLC5A2*/*TYK2*/*HSD17B13* within sampling noise; *PNPLA3* 13.04% LD retention; GIPheno concordance. |
| **13** | Discussion — Key results | Summarise key findings against study objectives. | Section 4 (paragraphs 1–4): Synthesises *SLC5A2* HbA_1c_ unmasking, *G6PD* diagnostic bias, *PNPLA3* vs. *HSD17B13* cardiovascular trade-offs, localized *GIPR* pLoF, and *TYK2* p.Pro1104Ala homozygote vigilance. |
| **14** | Discussion — Limitations | Discuss limitations and priority external validations. | Section 4 (paragraphs 2, 5–6): Details ALT non-linearity/winner's-curse/EHR ascertainment for MASLD, low Pan-UKBB SAS power, UKB overlap, chrX *G6PD* absence, multi-signal coloc.susie completed (Table S12A) and cisMR-cML-DP completed (Table S12E), *SLC5A2* 4-SNP stress-testing (LD-aware LOO + independent CKD/eGFR), imaging/biopsy MASLD, and glucose-defined *G6PD* T2D. |
| **15** | Discussion — Interpretation | Provide cautious clinical and public-health interpretation. | Section 4: Moderates biomarker-MR claims, distinguishes SAS directional consistency from replication, clarifies *TYK2* rs34536443 homozygous (not heterozygous) TB risk, and frames GIPheno comparisons as ecological concordance. |
| **16** | Discussion — Generalisability | Discuss generalisability across ancestries and Indian subpopulations. | Section 4: Highlights 3-fold intra-India gradients in *SLC5A2*/*TMPRSS6*, 10-fold localized *TYK2* homozygosity spikes, and cis-LD decay at *PNPLA3*/*JAK2*. |
| **17** | Other — Funding | Describe funding sources and role of funders. | Title Page & Declarations: No external funding received. |
| **18** | Other — Data and data sharing | Provide data and code access links. | Title Page & Declarations: Public GWAS/GenomeIndia/GIPheno portals and GitHub/Zenodo archive (multiancestry-mr-genomeindia-incretin-jakstat-masld; doi:10.5281/zenodo.25404937). |
| **19** | Other — Conflicts of interest | Declare potential conflicts of interest. | Title Page & Declarations: None declared. |
| **20** | Other — Ethics & AI disclosure | Report ethics waiver and AI-assisted writing disclosure. | Title Page & Declarations: IEC exemption IEC/AIIMS/Kalyani/Certificate/2026/264 (14 Dec 2026); generative AI tools (Google Gemini) disclosure included. |

*Checklist completed in full compliance with the STROBE-MR Statement (Skrivankova et al., JAMA 2021; BMJ 2021) for journal submission.*
